# Probiotics Influence Preterm Infant Gut Microbiome Composition and Functionality

**DOI:** 10.64898/2026.12.21.26371146

**Authors:** D.H. Klerk, J.B.F. Hulscher, B.E. Lahr, C.L. Brunsch, O.C. van Varsseveld, S.A. Abrudan, A. Maatman, H.A. Bouma, K. de Bruyn, N.L. Mulder, A.F. Bos, S.J. Gordijn, T. Plosch, J.F. de Boer, A. Zhernakova, J.R. Prins, T. Sinha, E.M.W. Kooi

## Abstract

Clinical and perinatal drivers of the preterm infant gut microbiome, and its links to health outcomes, remain poorly understood. We applied metagenomic sequencing to 577 faecal samples from 133 very preterm infants over the first eight weeks of life, alongside maternal faecal samples (n=82) and longitudinal faecal bile acid profiling (325 samples). Routine probiotic supplementation was introduced halfway through the study (n=84 received probiotics). Probiotics were the main factor associated with gut microbiome composition and a shift towards increased bile acid deconjugation. Probiotics were also associated with improved clinical outcomes, including a decreased incidence of necrotizing enterocolitis (NEC) and reduced time to reach full enteral feeding. Beyond probiotic species, *E. coli* presence was associated with microbiome composition, more abundant after vaginal birth, and transmitted from the maternal gut. NEC was associated with increased *Klebsiella pneumoniae* abundance. Concluding, probiotics substantially modified preterm gut microbiome composition and function, with associated clinical benefit.

---

Gut microbiome development of preterm infants differs substantially from that of term-born infants.^1–3^ In term-born infants, the gut is typically dominated early in life by commensal anaerobes such as *Bifidobacterium*.^4^ In preterm infants, the gut is first dominated by *Staphylococcus* and subsequently transitions to a *Klebsiella*-, *Enterococcus*-, or *Escherichia*-dominated community.^1,5^ Preterm birth, and particularly extreme prematurity, is associated with an increased abundance of potential pathogens.^3,6,7^ Long-term data remains scarce, but gestational age is suggested to imprint on infant gut microbiome composition up to four years of age.^8^ Whilst the main drivers of gut microbiome in term-born infants are feeding type, onset and mode of delivery, the factors driving the gut microbiome in preterm-born infants remain largely unknown.^4^ Preterm-born infants are exposed to many factors that may disrupt early gut microbiome development, including maternal and neonatal clinical factors, therapeutic agents such as antibiotics, intestinal and immune immaturity as well as exposures associated with the neonatal intensive care unit (NICU) environment.^3,6,9^ Finally, preterm birth often causes reduced availability of mother’s own milk, resulting in use of donor milk of formula, affecting microbial composition.^10^

Disruption of early microbiome development is associated with short- and long-term complications, such as feeding intolerance or the development of necrotizing enterocolitis (NEC), the most significant gastrointestinal emergency of prematurity. Species level studies have shown increased abundances of *Klebsiella pneumoniae*, uropathogenic strains of *Escherichia coli*, *Enterococcus faecalis*, *Clostridium* species, and *Enterobacter cloacae* in infants with NEC.^7,11–13^ Reports of microbiome alterations associated with NEC have been inconsistent, gut microbial composition appears to be linked to disease risk in some infants but not in others, and no single microbial signature has been reproducibly identified across cohorts.^14^

Despite growing interest in preterm microbial development, important gaps remain. Most longitudinal studies have relied on 16S rRNA gene sequencing, which lacks species- and strain-level resolution, whereas metagenomic sequencing studies are often restricted to a specific clinical question.^1,11,12,15–17^ In addition, most studies have been limited by sparse clinical metadata, the absence of maternal gut microbiome profiling, and lack functional analyses, hindering a comprehensive understanding of early preterm microbiome development. Strain-resolution studies show that colonizing bacteria may be acquired from the NICU environment, but no studies have evaluated maternal transmission in preterm-born infants yet.^18,19^ Finally, while supplementation with a multi-strain probiotic containing *B. longum infantis, B. animalis lactis* and *S. thermophilus* has been introduced across all NICUs in the Netherlands, metagenomic data on understanding its impact on gut microbiome composition remains scarce.^20–22^

To address these gaps, we present a cohort of 133 infants with 577 faecal samples, and their mothers (82 faecal samples), longitudinally analysed using shotgun metagenomic sequencing, including a natural experiment with probiotics and functional analysis using faecal bile acids (BAs, 325 samples, 112 infants). We found probiotic supplementation to be the dominant factor associated with gut microbiome composition, function and associated with positive clinical outcomes.

## Results

### Cohort overview and overall gut microbiome composition of preterm born infants

We applied metagenomic sequencing to 577 faecal samples from 133 very preterm infants (gestational age (GA) ≤30 week or birth weight (BW) ≤1000 grams) included in the NeoLifeS Mickey Mouse single-centre observational cohort study, in the first eight weeks of life, Figure 1a. The cohort included a natural experiment, as routine probiotic supplementation was introduced in the Netherlands halfway through the study (84 infants received probiotics). Median GA at birth was 27+6 weeks+days, ranging from 23+6 to 32+4, with a median BW of 1000 grams, ranging from 550 to 1810. Mother’s own milk (MOM) was the most prominent type of enteral feeding in 84% of infants. The other 16% received predominantly donor milk (12%) or formula (4%). Finally, at the time of sample collection, 76% of infants had received antibiotic treatment. The full details of the cohort can be found in Table 1 and Supplemental Table 1. In addition, maternal faecal samples were available for 82/113 mothers and included in the analysis. Additional data on maternal environment and health (n=71) is available in Supplemental Table 2.

**Fig. 1.**
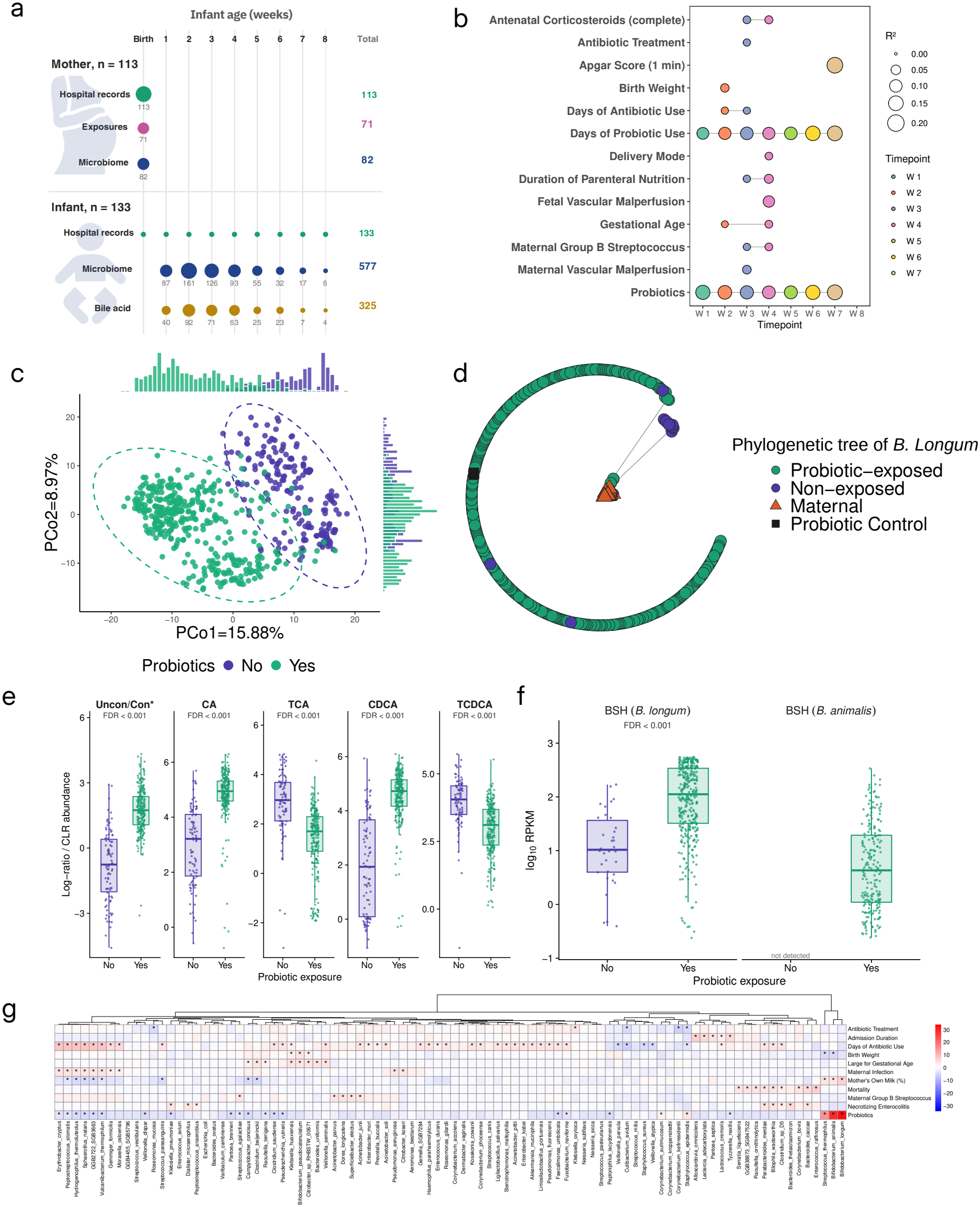
Associations of probiotic supplementation with gut microbial composition and bile acid metabolism in preterm infants. a, Cohort overview. Faecal samples from 133 preterm infants (n = 577; W1–W8; median 4 per infant, IQR 2–5; 84 received probiotics), 82 mothers and the probiotic product (n = 2). Samples (infants) per week, W1–W8: 87 (75), 161 (115), 126 (91), 93 (63), 55 (39), 32 (25), 17 (11) and 6 (5). b, PERMANOVA of clinical variables per week on species-level Aitchison distances (W1–W7; W8 not tested, n = 6). All PERMANOVAs used 10,000 permutations and marginal sums of squares, adjusted for sequencing depth and DNA concentration. Variables were tested if ≥10 infants had data; each category had ≥5 infants and the largest category held ≤95%. Shown: P < 0.001 (all FDR < 0.01, Benjamini–Hochberg within week); dot size, R²; colour, week. The probiotic association persisted with one sample per infant per week (W1–W6). **c**, PCoA coloured by probiotic exposure at sampling (exposed, 368 samples from 84 infants; unexposed, 209 from 64; 15 infants in both). Pooled PERMANOVA: R² = 10.9%, *P* = 1 × 10⁻⁴ (minimum attainable); also significant per week (**b**). Ellipses, 95% normal confidence regions; marginal histograms, PCo1 and PCo2. **d**, Maximum-likelihood (RAxML) StrainPhlAn 4 tree of *Bifidobacterium longum* (SGB17248) from 367 infant samples (circles; 351 exposed from 82 infants, 16 unexposed from 10), 49 maternal samples (triangles) and 2 probiotic product samples (squares). Maternal strains cluster as subsp. *longum*, exposed-infant strains with the probiotic-derived subsp. *infantis*; a small subsp. *nexti* cluster is also present. **e**, Uncon/Con* log-ratio and CLR-transformed bile acids in exposed (235 samples from 78 infants) and unexposed (90 from 44) samples; 6 infants contributed to both. *ln(summed unconjugated/summed glyco- and tauro-conjugated bile acids), excluding sulphated species. Mixed models adjusted for postnatal age; FDR < 0.001 for all five (Benjamini–Hochberg across 805 tests: 35 variables × 23 coordinates; Supplementary Table 3). CA, cholic acid; TCA, taurocholic acid; CDCA, chenodeoxycholic acid; TCDCA, taurochenodeoxycholic acid. **f**, Bile salt hydrolase (BSH) gene abundance (ShortBRED, log₁₀ RPKM) in samples where detected. *B. longum* BSH (WP_007052221.1) was detected in 34 of 209 unexposed (17 infants) and 353 of 368 exposed samples (83 infants) and was higher with exposure (β = 0.94 log₁₀ RPKM, ∼8.7-fold; FDR = 1.8 × 10⁻⁹; n = 387 samples, 99 infants). *Bifidobacterium animalis* subsp. *lactis* BSH (WP_004217908.1) was detected only in exposed samples (212 of 368; 77 infants) and was not tested. **g**, *t* values of clinical variables versus CLR-transformed species abundances (up to 577 samples, 133 infants; variables screened as in **b**). Shown: the eleven variables with the most associations at FDR < 0.05 and the 92 species with at least one. *FDR < 0.05 (Benjamini–Hochberg, 6,364 tests: 172 species × 37 variables). Mixed models in **f** and **g** were adjusted for sequencing depth, DNA concentration and postnatal age. All mixed models included a random intercept per infant; *P* values from likelihood-ratio tests. Box plots (**e**, **f**): median, IQR and 1.5 × IQR whiskers; points, samples.

**Table 1.** Clinical characteristics of infants included in the cohort.

| **Clinical variable** | **Full cohort**,<br>n=133<sup>1</sup> | **No probiotics**<br>n=49<sup>1</sup> | **Probiotics**<br>n=84<sup>1</sup> | **p-value**<sup>2</sup> |
|---|---|---|---|---|
| Maternal antibiotic use | 47 (36%) | 19 (40%) | 28 (34%) | 0.45 |
| Antenatal corticosteroids (completed course) | 78 (66%) | 32 (74%) | 46 (61%) | 0.16 |
| Placental lesions *(n=91)* | 81 (61%) | 25 (51%) | 56 (67%) | 0.10 |
| Preeclampsia or HELLP | 19 (15%) | 8 (17%) | 11 (13%) | 0.61 |
| Twin birth | 44 (33%) | 18 (37%) | 26 (31%) | 0.57 |
| Mode of delivery (caesarean) | 69 (52%) | 26 (53%) | 43 (51%) | 0.86 |
| **Gestational age (weeks)** | **27.86 (23.86–32.57)** | **28.86 (23.86–30.71)** | **27.71 (24.14–32.57)** | **0.004** |
| **Birth weight (grams)** | **1,000 (550–1,810)** | **1,150 (600–1,810)** | **955 (550–1,760)** | **0.008** |
| Sex (male) | 61 (46%) | 21 (43%) | 40 (48%) | 0.72 |
| Small for gestational age (<p10) | 36 (27%) | 12 (24%) | 24 (29%) | 0.69 |
| Apgar score at 5 minutes | 7 (2–10) | 8 (3–9) | 7 (2–10) | 0.50 |
| Duration of NICU admission (days) | 25 (7–112) | 22 (8–112) | 25 (7–78) | 0.84 |
| **Duration of parenteral nutrition (days)** | **7 (3–49)** | **8 (4–49)** | **7 (3–18)** | **<0.001** |
| **Time to full enteral feeding (days)** | **8.0 (4.0–21.0)** | **9.0 (4.0–21.0)** | **8.0 (6.0–19.0)** | **0.009** |
| Mother's own milk received (%) | 84 (0–100) | 81 (0–100) | 86 (7–100) | 0.64 |
| Antibiotics in first 48 h | 96 (72%) | 36 (73%) | 60 (71%) | 0.84 |
| Days of antibiotic treatment | 3 (0–25) | 3 (0–25) | 3 (0–24) | 0.34 |
| Surgery | 5 (3.8%) | 3 (6.1%) | 2 (2.4%) | 0.36 |
| **Necrotizing enterocolitis** | **11 (8.3%)** | **7 (14.3%)** | **4 (4.8%)** | **0.10** |
| Culture-proven sepsis | 27 (20%) | 9 (18%) | 18 (21%) | 0.82 |
| PDA, clinically significant | 21 (16%) | 9 (18%) | 12 (14%) | 0.62 |
| **Intraventricular haemorrhage** | **46 (35%)** | **23 (47%)** | **23 (27%)** | **0.025** |
| Mortality | 7 (5.3%) | 2 (4.1%) | 5 (6.0%) | >0.99 |

HELLP, hemolysis elevated liver enzymes low platelets. NICU, neonatal intensive care unit. PDA, persistent ductus arteriosus. <sup>1</sup>Median (range) for continuous variables; n (%) for categorical variables.
<sup>2</sup>Wilcoxon rank sum test; Fisher's exact test

Overall infant gut microbiome composition was not significantly associated with postnatal age in weeks (Supplemental Figure 1a, p=0.51). Shannon diversity did not increase over time in both infants born <28 weeks and those born ≥28 weeks gestational age (Supplemental Figure 1b, p=0.77), though a significant difference was seen in week 2 (p=0.03). Days of infant antibiotic use prior to faecal sampling were negatively associated with alpha diversity (Shannon, t=−6.46, p<0.001, Supplemental Figure 1c). However, antibiotic treatment of less than three days, a typical treatment duration for suspected early onset sepsis, was not associated with alpha diversity (Supplemental Figure 1d). Delivery mode was associated with the second principal component (Methods, Supplemental Figure 1e, PC2, t = 4.33, FDR = 0.0025). Most infants (84%) received predominantly MOM and MOM intake was associated with the first principal component (Methods, PC1, t = −5.17, FDR <0.001) but not with Shannon diversity (Supplemental Figure 1f, FDR = 0.30).

### Probiotics shape preterm infant gut microbiome composition and function

Variation in the overall infant gut microbiome across the first seven postnatal weeks was associated with 14 clinical factors (Methods, unadjusted p<0.001, 10,000 permutations, Figure 1b). Week 8 was not analysed due to insufficient samples (n=6). Probiotic exposure, both dichotomous and total amount of days, was the most dominant explanatory variable, associated with microbial composition from week one through week seven and the single strongest factor from weeks one through six (R² ≈ 0.11–0.14). Other associated factors were neonatal antibiotic exposure (both cumulative days of use and any exposure as a dichotomous variable), BW, GA, mode of delivery, maternal group B streptococcal colonization, completed antenatal corticosteroid course, duration of parenteral nutrition, Apgar score at one minute, and maternal and foetal vascular malperfusion within the placenta.

At the NICU in which this study was conducted, all infants born after March 2^nd^, 2022, received probiotics, which was about halfway through the cohort study, allowing us to explore the effects of probiotic use. In general, infants in the probiotic subgroup (n=84) were slightly younger and smaller (median GA 27.6 vs. 28.6, p=0.01, median BW 940 vs. 1135, p=0.006) compared to the pre-probiotic subgroup (n=49), see Table 1 for the full group characteristics. Probiotics were significantly associated with overall microbial composition, with clear separation between probiotic-exposed and unexposed infants along the first two principal coordinates (PC1, t = −19.94 and PC2, t = −9.0, both FDR < 0.001, Figure 1c). Probiotics were also associated with higher Shannon diversity at weeks one, two, three and five (p < 0.01, Supplemental figure 2a), consistent with a significant overall positive association across all eight weeks, (t = 5.12, FDR <0.001). The major species associated with beta diversity (PC1) were *Bifidobacterium animalis*, *Bifidobacterium longum, Streptococcus thermophilus*, *Staphylococcus epidermidis* and *Escherichia coli*. After removal of the species included in the probiotic supplementation, five taxa were significantly associated with probiotic exposure (FDR<0.05, Supplementary Figure 2b). *Staphylococcus epidermidis*, *Corynebacterium aurimucosum*, and *Clostridium neonatale* were enriched in probiotic-exposed infants, whereas *Pantoea brenneri* and *Veillonella dispar* were depleted.

Phylogenetic tree of *Bifidobacterium longum* dominant strain (Methods) demonstrated separate clustering of infants and mothers (Figure 1d). Among the 49 never-exposed infants, 30 (61%) had no detectable *B. longum*. Unexposed samples rarely contained *B. longum* (22% versus 99% of exposed samples) and only at low abundance (median 0.04% versus 35%). Two probiotic exposed infant samples with a *B. longum longum* dominant strain clustered together with maternal samples, eight non-exposed infants clustered separately with newly discovered *B. longum nexti* as the dominant strain.^23^ Infants who received *B. longum infantis* as probiotic supplementation cluster together and show identical strains as the *B. longum infantis* found in the probiotic controls (coloured in black, DNA isolated from the sachets used for infant supplementation, supplementary Figure 2c). Two non-supplemented infants show clustering together with the probiotic-supplemented infants. These findings could be explained by mislabelling or contamination (not-proven, and two separately collected and processed samples from the same infants show presence of probiotic derived *B. longum infantis*), or by horizontal transmission in the NICU environment. Together, this indicates that *B. longum* colonization in this cohort was driven predominantly by probiotic supplementation.

Bile acids (BAs) have a role in microbiome maturation in mouse models,^24^ are associated with antibiotic administration in infants,^25^ and NEC development.^26^ Given these important roles of BAs in preterm infants we quantified 22 BAs in the faeces of infant samples (n=325) from week one through week eight. This included 7 primary and 15 secondary BAs. Probiotic supplementation was by far the strongest factor associated with the infant faecal BA profile (Figure 1e). Of the 22 measured BA species, 19 were associated with probiotic exposure at FDR <0.05 and 17 at FDR <0.001 (Supplemental Table 3). The unconjugated-to-conjugated log-ratio (Methods) was higher in exposed infants (β = 2.61, FDR 2.4 × 10⁻³³), indicating a shift towards unconjugated BAs. This was most evident among primary BAs: the conjugated forms taurocholic acid (TCA), taurochenodeoxycholic acid (TCDCA), glycocholic acid (GCA) and glycochenodeoxycholic acid (GCDCA) were depleted, whereas their unconjugated counterparts, cholic acid (CA) and chenodeoxycholic acid (CDCA), were enriched (all FDR < 0.001). The same pattern was present when samples were stratified by week of life (Supplementary Figure 3). These findings suggest that probiotic exposure is associated with increased BA deconjugation.

BA deconjugation is mediated by bacterial bile salt hydrolases (BSH), which cleave the amide bond that links glycine or taurine to the BA, releasing the free BA and the amino acid.^27,28^ To investigate whether the observed BA profile reflected BSH-encoding bacteria introduced by the probiotic, we quantified BA–modifying genes in infant faecal samples using a curated catalogue of bacterial BA–modifying proteins, including BSH, bile acid–inducible (*bai*) and hydroxysteroid dehydrogenase (HSDH) families.^29^ Of the screened markers, two BSH genes showed the strongest association with probiotic exposure, corresponding to *Bifidobacterium longum* (WP_007052221.1) and *B. animalis* subsp. *lactis* (WP_004217908.1). Both were abundant in the sequenced probiotic product itself, confirming their origin. Detection of the *B. longum* BSH gene rose from 16.3% of samples in unexposed infants to 95.9% in exposed infants (FDR 3.2 × 10⁻⁴⁵), while the *B. animalis* BSH gene was absent from all 209 unexposed samples and detected in 57.6% of exposed samples. BSH gene carriage was associated with a higher fraction of unconjugated BAs in faeces after adjustment for probiotic exposure, with carriage of the *B. longum* BSH gene associated with a higher unconjugated-to-conjugated ratio (β = 1.50, 95% CI 0.99 to 2.00; FDR=3.3 × 10⁻⁷), lower TCA and TCDCA, and higher CA and CDCA. *Bai* genes, which are needed for 7α-dehydroxylation of primary to secondary BAs, were virtually absent (no *bai* marker exceeded 2.2% prevalence in infant samples), and secondary BAs made up only a minor fraction of faecal BAs (median 5.0%, IQR 2.4–11.0). This fraction was lower, in samples from exposed infants (median 4.0%, IQR 1.7–8.6 versus 8.9% 4.5–19.5; p = 6.0 × 10⁻⁶). Probiotic exposure thus increased the pool of unconjugated primary BAs, mainly CA and CDCA, without increasing their conversion to secondary BAs.

Examining the maternal, clinical and environmental factors in Table 1, 27 of the 37 factors tested showed at least one association with species abundance (FDR < 0.05). The 11 factors associated with five or more species are shown in Figure 1g. Probiotic administration produced the strongest individual associations, including an increase in *Bifidobacterium* and *Streptococcus thermophilus* species and a decrease in *Veillonella* and *Clostridium* species. Other factors included antibiotic duration, MOM, NICU admission duration, maternal group B streptococcal carrier, NEC and mortality.

In the 133 infants with available metagenomic sequencing data, NEC incidence was 4.8% in the probiotic exposed group versus 14.3% in the non-exposed group (p=0.10). Infants in the probiotic-exposed group were significantly smaller and younger (Table 1). Due to the known association of NEC with birthweight^30^, we adjusted for this and found a significant association of NEC with probiotics (aOR 0.20, 95% CI 0.05, 0.77, p=0.020). This effect was similar when considering adjustment for GA, or combined adjustment with both factors. Infants who received probiotics reached full enteral feeding in a median of 8 days (range 6-19) vs 9 (range 4-21) days, p=0.009. This difference remained significant after adjustment for birthweight (−1.1 days, 95% CI −2.0, −0.1, p=0.026). Probiotics exposure was also associated with a decreased duration of parenteral nutrition (p<0.001), which remained significant after birthweight correction.

Overall, probiotic administration was the dominant factor associated with early preterm infant gut microbiome composition and was associated with better clinical outcomes, including a lower incidence of NEC and a shorter time to achieve full enteral feeding. Strain-level analysis showed that most probiotic-exposed infants were colonized by the *B. longum subsp. infantis* strain as found in the probiotic supplement. Finally, probiotic supplementation was associated with increased unconjugated BAs in faeces, consistent with the increase seen in BSH genes carried by the supplemented strains and providing evidence of their functional activity in the infant gut.

### Preterm gut microbiome clustering dependent on E. coli colonization

Next, we investigated microbiome dynamics in premature infants after removing probiotic species from the analyses. *Escherichia coli* was the most important species associated with preterm gut microbial composition, with samples lacking *E. coli* separating from most *E. coli*-colonized samples (t = −40.4, FDR <0.001, Figure 2a). *E. coli* abundance was associated with delivery mode (t = −5.03, FDR <0.001) and significantly more abundant in infants delivered by vaginal birth (48%) at postnatal weeks one through five (Figure 2b). Mode of delivery is sometimes dictated by maternal rather than infant health (e.g. preeclampsia resulting in emergency caesarean section). Therefore, infants delivered through a caesarean section, often have a lower perceived risk of early-onset neonatal infection and are less likely to receive (empirical) antibiotics compared to vaginally delivered infants (supplemental Table 4). These differences were not associated with *E. coli* abundance. Mode of delivery (52% caesarean) was not associated with maternal gut microbiome composition (Supplementary Figure 2d) and only associated with presence of maternal *Phascolarctobacterium faecium* (FDR=0.014).

**Fig. 2.**
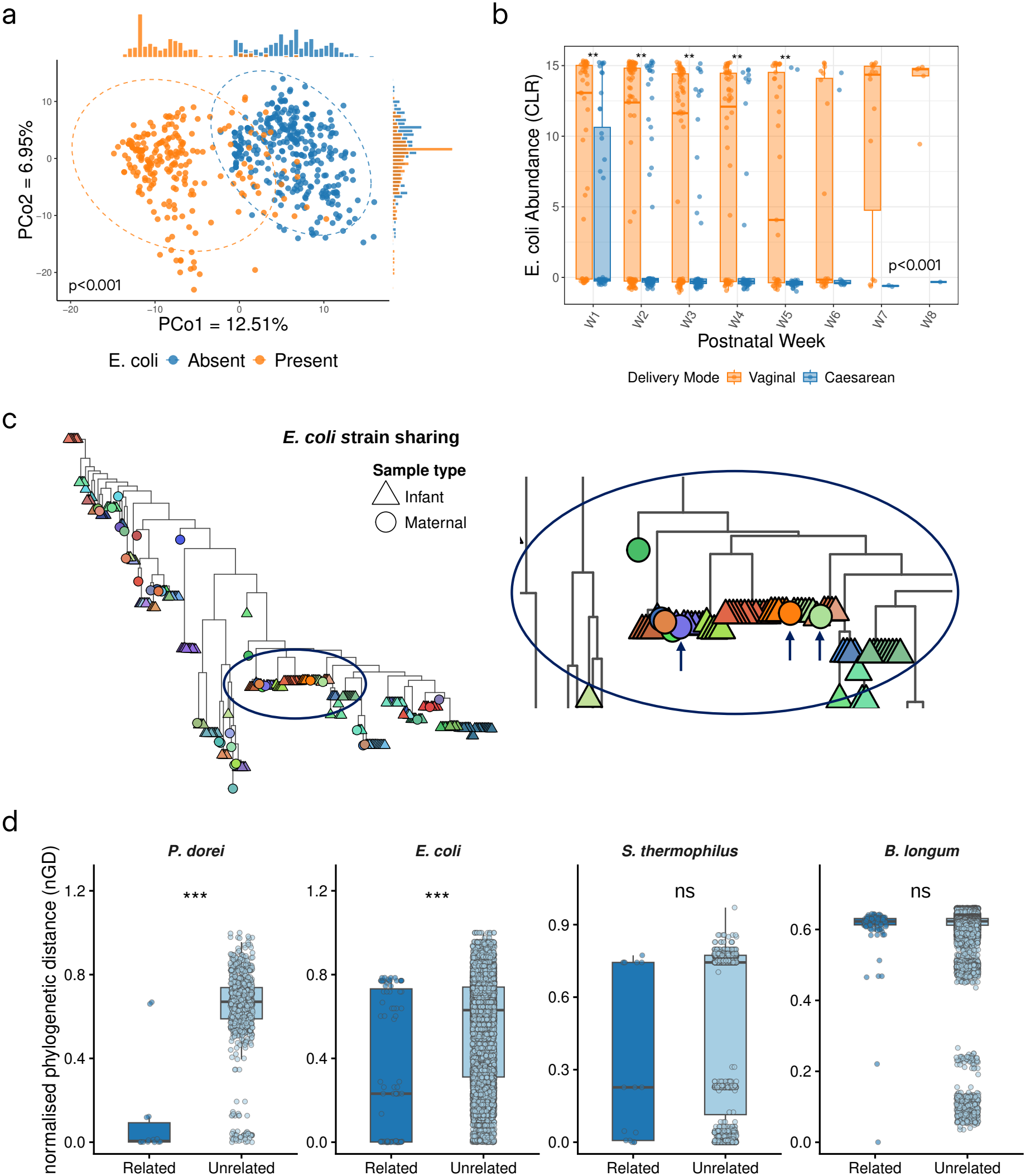
***Escherichia coli* colonization, delivery mode and mother-to-infant strain transmission in preterm infants. a**, PCoA of species-level Aitchison distances after removal of the probiotic species (*Bifidobacterium longum*, *Bifidobacterium animalis* and *Streptococcus thermophilus*), coloured by *E. coli* presence (present, 254 samples from 76 infants; absent, 323 from 94; 37 infants in both). PERMANOVA (10,000 permutations, marginal sums of squares, adjusted for sequencing depth and DNA concentration): R² = 9.1%, *P* = 1 × 10⁻⁴ (minimum attainable). Ellipses, 95% normal confidence regions; marginal histograms, PCo1 and PCo2. **b**, CLR-transformed *E. coli* abundance by delivery mode per week. Samples (vaginal, caesarean): W1, 47, 40; W2, 83, 78; W3, 71, 55; W4, 52, 41; W5, 33, 22; W6, 20, 12; W7, 15, 2; W8, 5, 1. **FDR < 0.01 (two-sided Wilcoxon rank-sum test per week; Benjamini–Hochberg across all eight weeks). Overall, *E. coli* abundance was lower after caesarean delivery (mixed model with a random intercept per infant, adjusted for postnatal age, sequencing depth and DNA concentration; 577 samples, 133 infants; β = −4.85 CLR units; likelihood-ratio test *P* = 1.4 × 10⁻⁶). **c**, Maximum-likelihood (RAxML) StrainPhlAn 4 tree of *E. coli* (SGB10068) from 239 infant samples (69 infants; triangles) and 35 maternal samples (circles); colours indicate family. Inset, mother–infant pairs clustering together. Of 25 infants with a profiled maternal *E. coli* strain, 10 (40%) shared a strain with their mother (nGD at or below the species-specific cut-off; Methods). **d**, Normalized phylogenetic distances (nGD) between maternal and infant samples from related (same family) and unrelated pairs. Sample pairs (related, unrelated): *Phocaeicola dorei*, 14 and 910; *E. coli*, 96 and 8,199; *S. thermophilus*, 12 and 1,550; *B. longum*, 120 and 17,863. ***FDR < 0.001 (two-sided permutation test, 10,000 permutations; Benjamini–Hochberg across the 20 species with at least one related pair). Box plots (**b**, **d**): median, IQR and 1.5 × IQR whiskers; points, samples (**b**) or sample pairs (**d**).

Given that we found more *E. coli* in infants delivered via a vaginal delivery, we questioned its possible maternal original through strain analysis. The phylogenetic tree of *E. coli* showed that members of the same family frequently clustered together, with this pattern observed across multiple families (Figure 2c). Consistent with this pattern, normalized phylogenetic distances were significantly smaller between related mother–infant pairs than between unrelated mother–infant pairs. In contrast, probiotic species showed no evidence of familial clustering, and phylogenetic distances did not differ significantly between related and unrelated mother–infant pairs (Figure 2d). Among the 25 mother–infant pairs in which *E. coli* (SGB10068) was detected in both mother and infant, 40% of infants shared an identical strain with their mother (n=10). Maternal strain sharing was observed as early as week 1 and persisted up to week 8. In most of these infants (7/10), maternal strain sharing was detected at multiple time points, with a median of 80% of samples per infant showing an *E. coli* strain identical to that detected in the mother. Clinical characteristics did not differ significantly between infants with and without evidence of maternal strain sharing (Supplementary Table 5). Though less abundant than *E. coli*, *Phocaeicola dorei* also showed signs of strain sharing, with normalized phylogenetic distances smaller in related pairs (Figure 2d).

In conclusion, after excluding probiotic species from the analysis, *E. coli* presence emerged as a major factor associated with overall gut microbiome composition in preterm infants, separating samples into two distinct compositional clusters. *E. coli* abundance was higher in vaginally delivered infants, and strain-level analyses indicated that, in a substantial proportion of infants, *E. coli* strains were identical to those from the maternal gut microbiome and was not associated with negative clinical outcomes.

### Association of Necrotizing Enterocolitis with Microbial Composition

Finally, we explored the preterm gut microbiome composition in infants who developed NEC in this cohort (n=11) compared with those who did not. After removing probiotic species, and samples taken after NEC onset, we did not find differences in Shannon diversity or overall preterm gut composition between infants who developed NEC and those who did not (Figure 3a and b). Differential abundance analysis identified three bacterial species that were significantly more abundant in samples preceding NEC onset (FDR <0.05, Figure 3c): *Bacteroides thetaiotaomicron* (t = 5.17, FDR < 0.001), *Klebsiella pneumoniae* (t = 4.06, FDR =0.008) and *Dialister micraerophilus* (t = 3.52, FDR =0.039). After building a prediction model for NEC based on microbial species (including probiotics species), *Klebsiella pneumoniae* and *Bifidobacterium longum*, were selected in the large majority of leave-one-out (LOO) cross-validation folds (119/128). After adjusting for birthweight, higher pre-NEC *K. pneumoniae* abundance was associated with increased NEC odds (Figure 3d, OR per unit log abundance: 1.10, 95% CI 1.01–1.20, p = 0.023,). In line with the association with decreased NEC incidence, higher *B. longum* abundance trended in the protective direction (OR 0.93, 95% CI 0.85–1.01, p=0.10). Given the small number of NEC cases, these findings should be interpreted solely as hypothesis-generating.

**Fig. 3.**
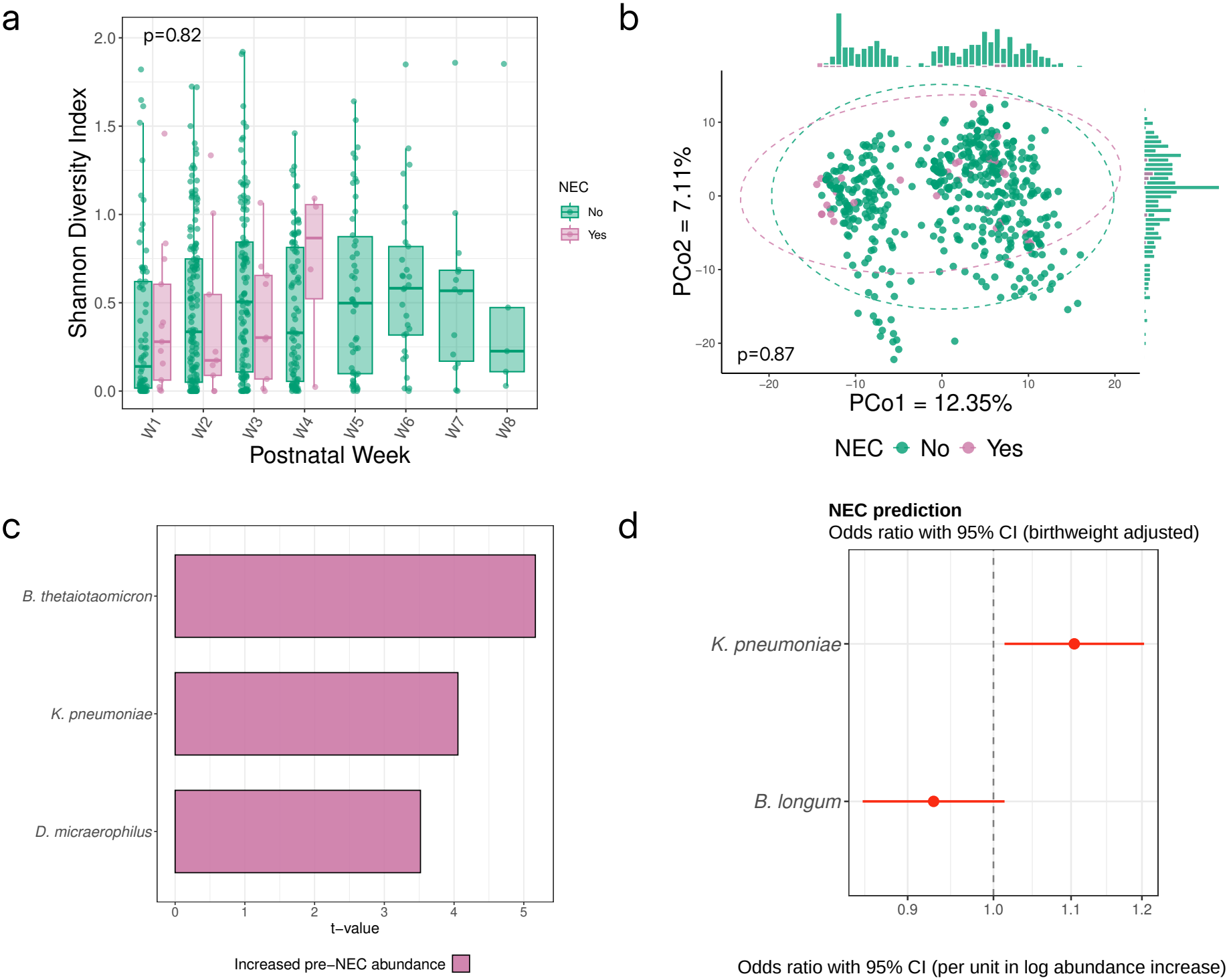
Gut microbiome composition before the onset of necrotizing enterocolitis in preterm infants. **a**, Shannon diversity in infants who did and did not develop necrotizing enterocolitis (NEC), per week, after removal of the probiotic species. Only samples collected before or on the day of NEC onset were included (NEC, 35 samples from 11 infants, median 8 days before onset; no NEC, 518 samples from 121 infants). Samples (no NEC, NEC): W1, 72, 13; W2, 148, 9; W3, 114, 9; W4, 86, 4; W5, 50, 0; W6, 29, 0; W7, 14, 0; W8, 5, 0. Diversity did not differ at W1–W4 (two-sided Wilcoxon rank-sum test; FDR ≥ 0.51, Benjamini–Hochberg across four weeks) or overall (β = −0.10, *P* = 0.37). **b**, PCoA of species-level Aitchison distances of the samples in **a**, coloured by NEC status. Ellipses, 95% normal confidence regions; marginal histograms, PCo1 and PCo2. **c**, *t* values of species whose CLR-transformed abundance before onset was associated with NEC (FDR < 0.05; Benjamini–Hochberg across 5,880 tests: 35 variables × 168 species). **d**, Odds ratios (95% CI, log scale) for NEC per unit increase in log relative abundance of *Klebsiella pneumoniae* and *Bifidobacterium longum*, from one logistic regression adjusted for birth weight. One sample per infant: closest before onset for NEC infants and earliest for controls, within the postnatal age range of the NEC samples (n = 128 infants, 11 with NEC); probiotic species were retained. The two species ranked highest by univariate AUC among 610 species with >1% prevalence (the same pair in 119 of 128 leave-one-out folds). *K. pneumoniae*, OR = 1.10 (1.01–1.20), *P* = 0.023; *B. longum*, OR = 0.93 (0.85–1.01), *P* = 0.098. Leave-one-out AUC, 0.63 (95% CI 0.41–0.85) for the two species and 0.71 (0.49–0.93) with birth weight. Mixed models (**a**, **c**) included a random intercept per infant and were adjusted for postnatal age, sequencing depth and DNA concentration; *P* values from likelihood-ratio tests. Box plots (**a**): median, IQR and 1.5 × IQR whiskers; points, samples.

## Discussion

In this prospective cohort of 133 preterm infants and their 113 mothers, we characterized longitudinal infant gut microbiome development across the first eight weeks of life using shotgun metagenomic sequencing of 577 infant and 82 maternal samples. The most dominant factor associated with microbial diversity, composition and function in infants was probiotic supplementation. In addition, probiotics shifted faecal BA profiles (325 samples) toward unconjugated primary BAs, consistent with an increase seen in BSH genes of the supplemented *Bifidobacteria*. Clinically, probiotics were associated with a lower risk of NEC and earlier achievement of full enteral feeding.

Our findings strengthen emerging evidence that probiotic supplementation is a major driver of preterm gut microbiome development, even though previous evidence from metagenomic sequencing studies was generated using different probiotic formulations.^31^ Probiotic supplementation in the same formulation as used in this study, studied using 16S sequencing and IS-pro profiling, resulted in an increased abundance of *Bifidobacterium.*^32,33^ We also found this effect, and our combined metagenomic and BA data suggest that the supplemented probiotics were not only present in the gut, but also metabolically active.

Probiotic exposure was associated with increased abundance of unconjugated BAs, and BSH genes corresponding to the administered *B. longum* and *B. animalis* subsp. *lactis* strains were detected in nearly all exposed infants, but rare or absent in unexposed infants. BSH releases host-added glycine or taurine but does not generate secondary BAs, which requires bacterial 7α-dehydroxylation.^27,34^ That capacity was essentially absent in the preterm gut, with *bai* genes rare in all infants regardless of probiotic exposure, and neither *Bifidobacterium* species encoding *bai* genes. The shift was therefore one of deconjugation rather than secondary BA formation. Unconjugated BAs are more membrane-permeant and can cross bacterial membranes passively rather than requiring a transport system, particularly in Gram-negative bacteria. ^35,36^ Free unconjugated BAs may therefore accumulate intracellularly, where they can inhibit growth and contribute to colonization resistance in the preterm gut. Clinically, reduced BSH gene abundance is associate with poor health outcomes such as cholestasis.^37^

Probiotic supplementation was associated with improved clinical outcomes in our cohort. NEC incidence was reduced after probiotic implementation, after adjustment for birthweight (aOR 0.20, 95% CI 0.05, 0.77). This is in line with large meta-analyses confirming a reduced relative risk of NEC (RR 0.54, 95% CI 0.45–0.65) after probiotic implementation and studies reporting an increased incidence following probiotic cessation.^38–40^ Probiotic supplementation was also associated with a shorter time to reach full enteral feeding (TFEF), consistent with trials reporting this benefit for both single- and multi-strain probiotics.^41^ Several mechanisms may underlie these clinical benefits. The shift toward BA deconjugation observed is a possible mechanism, as deconjugation through *Bifidobacteria*, particularly of TCDCA, has been associated with reduced NEC risk through incompletely understood mechanisms.^34,42^ We could only confirm the link with probiotic supplementation, and did not find an association of TCDCA with NEC risk, likely due to the low number of NEC infants in this cohort. As a secondary mechanism, supplementation with *B. longum,* which trended toward risk reduction in our NEC prediction model, may improve digestion of human milk oligosaccharides (HMOs) abundantly present in human milk and known to lower NEC risk.^43,44^ Together, these mechanisms suggest that supplementation with *Bifidobacteria*, and *B. longum* in particular, promote healthy gut development.

Apart from probiotics, we found prolonged antibiotic use and delivery mode to influence microbiome composition.^45–47^ Prolonged infant antibiotic treatment was associated with a decrease in alpha diversity, in line with previous studies.^18,45^ In term born infants, the effect of delivery mode is far larger and driven largely by *Bacteroides*, acquired maternally during vaginal birth and largely absent after caesarean section.^5,25,46,48,49^ In our preterm cohort *Bacteroides* was rare, with *B. fragilis* most common (10 infants, median 80.0% abundance), as in other preterm cohorts.^18,31^ We suggest that birth mode matters less in preterm infants because the taxa that mediate its effect are missing, and other factors have a larger effect. In term born infants, diet is a strong microbial mediator, we likely did not see this effect due to the high percentage (a median of 84%) of MOM in the cohort.^10,25,45^ Some studies indicate that microbial changes associated with prematurity can persist up to four years of life, while others show convergence with healthy term microbiome patterns before the age of two years.^6,8^ Long-term health outcomes of early preterm gut microbiome disruptions may include obesity, type 1 diabetes, inflammatory bowel disease, asthma, and behavioural disorders later in life, but follow-up studies to capture effects specific to preterm gut microbiome perturbations do not yet exist.^50,51^

After removal of probiotic species from the analyses, *E. coli* was the species most associated with of overall gut microbiome composition. *E. coli* is one of the earliest colonizers of the neonatal gut, and its oxygen consumption helps create the conditions required by obligate anaerobes including *Bifidobacterium*.^52^ We did not find negative outcomes associated with *E. coli* abundance, but previous studies have reported *E. coli* colonization as a risk factor for NEC.^53^ In exclusively breastfed term infants *E. coli* co-occurs with *Bifidobacterium* at low relative abundance, engages in mutualistic cross-feeding on HMOs, and may contribute to colonization resistance towards pathogenic *Enterobacteriaceae*.^54^ This study is, to our knowledge, the first to describe *E. coli* as the primary driver of preterm infant gut microbiome composition in vaginal delivered infants.^55,56^ Its predominance in vaginally delivered infants and strain sharing suggests a maternal gut origin, which was also shown in a Dutch term-born birth cohort, where *E. coli* strain sharing was highest in the first weeks of life.^57^

Unlike previous studies, we did not find any differences in alpha diversity or overall gut microbiome composition related to the incidence of NEC.^58^ More recent studies suggest that only subcategories of NEC, such as late-onset NEC is associated with such changes, though we lacked the power to test for this.^18^ Like others, we did find several species associated with NEC, including *Klebsiella pneumoniae,* prior to onset of the disease, which may contribute to toll-like-receptor 4 mediated intestinal inflammation.^11,13,30,53^

This study has several limitations. First, probiotic administration was implemented halfway through the study in a non-randomized manner. However, this design is also an advantage, as randomized controlled trials can be limited by cross-contamination of control subjects.^59^ Second, the study is an observational single centre study with a relatively small cohort, and a low number of NEC cases, especially after probiotics implementation. Third, our study focused on microbial development during NICU admission and thus does not include long-term follow-up data. Finally, our BSH gene analysis reflects metabolic capacity rather than expression, and we did not measure transcription or enzyme activity directly.

In conclusion, our metagenomic study of deeply phenotyped preterm infants and their mothers demonstrated that probiotic supplementation and *E. coli* abundance are the major factors associated with early preterm gut microbiome composition. The association of probiotic supplementation with enhanced bile acid deconjugation and improved clinical outcomes, including lower NEC incidence and time to reach full enteral feeding, links microbial colonization to host metabolic function and neonatal health, underscoring the therapeutic potential of microbiome-targeted strategies in preterm infants.

## Methods

### Study design

Preterm born infants, born before 30 weeks of gestation and/or with a birth weight of less than 1000 grams, and admitted to a level IV NICU, were included through the observational NeoLifeS Mickey Mouse cohort study. Ethical approval for execution of the study (NTR NL9434) and subsequent DNA microbiome studies was obtained and registered under registration number: METC 2019/235, ABR: 68888.042.19. Exclusion criteria were any major abdominal diseases, such as abdominal wall defect or congenital intestinal atresia. All parents of included infants signed an informed consent form. The study design was an observational cohort study, and infants were not subjected to any interventions as a part of this study design. We started inclusion in May of 2021 and finalized inclusion in October 2023. Stool samples were collected twice weekly during admission by trained NICU nurses. Clinical data such as factors associated with preterm birth, obstetric complications, gestational age at birth, birth weight, sex, mode of delivery, (maternal and neonatal) medication use and feeding amount and type was collected by an independent researcher. In addition, the Dutch Questionnaire “Wat Eet Nederland” on maternal exposures, including education level, smoking, alcohol use and dietary patterns was distributed to mothers. RedCAP was used for data collection and storage.^60^ All registered clinical data was checked for accuracy by a second independent researcher. The diagnosis of NEC was confirmed through evaluation by both an independent neonatologist and a paediatric surgeon (independent of each other). Intraventricular haemorrhage on clinical ultrasound was diagnosed by a paediatric radiologist, and grading according to Volpe et al.^61^ was confirmed by a trained neonatologist. Placental lesions were confirmed and classified by a pathologist specialized in placental pathology. When defining mother’s own milk (MOM), we calculated the percentage of mother’s own milk, divided by the total amount of milk received up until the time of sample collection. If MOM was not available either pasteurized human donor milk or formula were given. Time to reach full enteral feeding was defined as the first day enteral feeding reached 150ml/kg (based on birth weight) of feeds based on their birthweight. The full list of clinical variables used in the analyses and their definitions can be found in Supplementary Table 6. Infants were included in the study from birth onwards until eight weeks of life, or until transferred to another hospital. Roughly halfway through the study, routine probiotic administration with a multi-strain probiotic (Proprems^®^: *B. longum subspecies infantis*, *B. animalis subspecies lactis* and *S. thermophilus)* was introduced as a change of standard practice in all NICUs in the Netherlands. This consisted of 0.5 grams (10^9^ colony forming units) freeze-dried bacteria, which was initiated when bolus feeding volumes reached 2mL, and continued daily until discharge or 35 weeks postnatal age.

### Sample collection

Overall, 746 faecal samples were collected from 152 infants and 85 mothers. From the complete cohort, 133 infants were included that had one stool sample successfully sequenced and passed quality control. Mothers submitted a single sample, usually collected in the weeks after birth. Infant samples were collected weekly during the first 8 weeks of NICU stay, with an average of 4.4 samples collected per infant. Meconium samples were excluded from the analysis, identified through visual inspection as black-coloured stool, collected within the first week after birth. Infant faecal samples were frozen at −20 °C within 10 min of collection from the infant diaper by trained NICU nurses, and within 48 hours aliquoted and stored at −80 °C until DNA extraction.

### Faecal microbial DNA extraction

Microbial DNA was isolated from ∼0.2g of faecal material using the QIAamp Fast DNA Stool Mini Kit (Qiagen, Germany) and the QIAcube (Qiagen), as per the manufacturer’s instructions, at the Groningen Microbiome Hub, with a final elution volume of 100 μl. DNA eluates were stored at –20°C. In total, 757 samples were sent for sequencing (746 infant and maternal faecal samples, six negative controls, three positive controls and two probiotic sachets). The negative controls consisted of sterile water and the positive controls of a mock microbial DNA community (ZymoBIOMICS Microbial Community Standard, Zymo Research), both included from the first step of the DNA isolation process. Probiotic sachets (Proprems^®^, NeoBiomics, Solna Sweden) were dissolved in 2mL of sterile water, as per the manufacturer’s instructions, prior to undergoing DNA isolation as previously described. 24 samples failed quality control prior to library preparation, including all six negative control samples. All negative control samples failed due to a DNA concentration <0.1ng/uL. All three positive controls passed quality control. In total, 728 infant and maternal samples, alongside three positive controls, both probiotic controls and one negative control were sent for library preparation and sequencing.

### Genomic library preparation, sequencing and quality control

All 734 DNA samples were sent to Novogene, Cambridge, UK for genomic library preparation and shotgun metagenomics sequencing. Sequencing libraries were prepared using the NEBNext® UltraTM DNA Library Prep Kit or the NEBNext® UltraTM II DNA Library Prep Kit (depending on the sample DNA concentration) and sequenced in a single batch using NovaSeq 6000 (PE150) sequencing with 2 × 150 bp paired-end chemistry (Illumina), as previously described.^62^ One negative control sample was sequenced despite failing all quality control checks to check for potential contamination. This negative control sample consisted of 70% of unclassified bacteria, followed by the anaerobic *Cloacibacterium caeni*, which was previously isolated from activated sludge of a wastewater treatment plant and considered contamination. However, no other samples contained this bacterium, confirming no cross-contamination with the infant faecal samples. All positive controls passed quality control, clustered closely together, and resembled the composition as described by the manufacturer (Zymo Research). The median number of reads was 20 022 454, and the cut-off was set at 3 million based on the histogram of clean reads (Supplemental Figure 4a). Based on this cut-off, 46 samples were omitted from the analysis, except for the remaining negative control. Finally, 7 duplicate samples (taken on the same day), 12 samples (9 infant, 3 maternal) far removed from their infant or maternal cluster, potentially due to mislabelling, and 4 meconium samples were excluded. Thus, a total of 665 samples, including 577 infant stool sample from 133 of the 152 infants, 82 maternal stool samples, three positive controls, two probiotic controls and one remaining negative control were processed for further analyses (Supplemental Figure 4b). All samples, except for the two probiotic controls were processed in the same batch. For the full overview of sample selection, see Supplementary Table 7.

### Profiling of the gut microbiome

Bioinformatic analysis was performed in-house using our bioinformatic pipeline (https://github.com/GRONINGEN-MICROBIOME-CENTRE/GMH_MGS_pipeline). In short, adapters were first trimmed from the gut microbiome sequencing reads with BBDuk (v39.01)^63^ (http://bbtools.jgi.doe.gov) and were then quality trimmed using KneadData tools (v0.10.0). Thereafter, the KneadData-integrated Bowtie2 tool (v2.4.2) was used to remove reads that aligned to the human genome (GRCh38/hg38), and the quality of the processed data was examined using the FastQC toolkit (v0.11.9). The taxonomic composition of metagenomes was profiled using the MetaPhlAn4 tool with the MetaPhlAn database of marker genes mpa_vOct22.^64^ For infants, species-level SGBs were retained for further analysis if they reached a relative abundance above 0.05% in at least one sample, in at least one unique infant, resulting in 172 SGBs for further analysis. A similar approach was used for mothers, with a relative abundance threshold set to 0.01%, and a prevalence cut off at 20%, resulting in resulting in 196 SGBs. Bacterial strain haplotypes were generated using StrainPhlAn4.^64^ For calculating *B. fragilis* presence, a relative abundance of 1% was used as a cut off.

### Associations between time point and alpha and beta diversity

To investigate microbial diversity within samples, the microbial alpha diversity of gut microbiome samples, as represented by the Shannon diversity index, was calculated on species relative abundances using the diversity function of the vegan (v.2.7-5) package in R (version 4.5.2). To test the association of gestational age, delivery mode and other clinical variables (phenotype) of interest with alpha diversity in each sample, we tested this as a fixed effect in a mixed model using the lmerTest package (v3.1-3) in R (Shannon diversity ∼ Clean_reads_P1 + DNA_conc + Postnatal_Age + Phenotypes + (1|Infant_ID)). Read depth, sample DNA concentration, and postnatal age were included as covariates, and sample ID as a random effect. To check whether the predictor variables in the mixed model displayed significant multi-collinearity, the variance inflation factor (VIF) was calculated, with a VIF>5 defined as significant multi-collinearity. In each fitted model, the VIF values were calculated for a single clinical variable together with sequencing depth, DNA concentration and postnatal age. VIF values were all below 2.5, indicating low risk of collinearity.

CLR transformation was then applied at species level. All microbial taxa, regardless of taxonomic level, were CLR-transformed using the geometric mean of the relative abundance of microbial species as the CLR denominator. Since CLR transformation cannot be applied to zero values, zeros were adjusted by adding half of the lowest non-zero value. To calculate the beta diversity between samples we used Aitchison distances performed on filtered CLR transformed data. The effect of time on the first 20 Principal Components was calculated using time point as a fixed effect in a mixed model using again the lmerTest package (PC1 ∼ Clean_reads_P1 + DNA_conc + Postnatal_Age + Phenotypes + (1|Infant_ID)). For all analyses, we controlled for false discovery with the Benjamini-Hochberg false discovery rate (FDR) procedure and set the p-value for significance at <0.05 (two-tailed). Probiotic species, *B. longum, B. animalis and S. thermophilus*, were all removed from the analyses on a species level, prior to CLR transformation from Figure 2 onwards, except for the prediction model utilized in Figure 3. A similar approach as described above was subsequently used to analyse the data in absence of probiotic species.

### Differential abundance analysis (associations between predictors and bacterial species)

To identify associations between clinical and phenotypic predictors and individual gut microbial species, we used a mixed-model framework implemented with the lmerTest package (v3.1-3) in R. For each species (CLR-transformed relative abundance) and each predictor tested, a base model (Species (CLR) ∼ Clean_reads_P1 + DNA_conc + Postnatal_Age + (1|MM_ID)) and a full model additionally including the predictor of interest (Species (CLR) ∼ Clean_reads_P1 + DNA_conc + Postnatal_Age + Predictor + (1|MM_ID)) were fitted using maximum likelihood (REML = FALSE), with participant ID (MM_ID) included as a random effect to account for repeated longitudinal sampling. Significance of each predictor was assessed using a likelihood ratio test comparing the full and base models, while the direction and magnitude of the association were extracted from the predictor’s coefficient (t-value) in the full model. This was repeated for every species-predictor combination. P-values were corrected for multiple testing across all species-predictor pairs using the Benjamini-Hochberg false discovery rate (FDR) procedure, with results considered significant at FDR <0.05. As noted above, probiotic species (*B. longum*, *B. animalis* and *S. thermophilus*) were excluded from a parallel analysis run in their absence.

### Associations between predictors and overall microbiome composition (PERMANOVA)

To test the effect of individual predictors on overall gut microbiome composition, we used the adonis2 function from the vegan package (v.2.6-4)^65^ in R. Aitchison distances were computed using a pseudo count of half the smallest non-zero abundance. Associations between individual predictors and overall gut microbiome composition were tested with adonis2 and 10,000 permutations. Analyses were performed separately at each postnatal week (timepoint) to account for the repeated-measures structure of the data. For each predictor, a model including read depth (Clean_reads_P1) and DNA concentration as covariates plus the predictor of interest (distance ∼ Clean_reads_P1 + DNA_conc + Predictor) was fitted. Variance explained (R²), the F-statistic and the permutation P value for the predictor term were extracted using marginal (type III) sums of squares (by = “margin”), so that each term was tested against the model containing all others. Samples with a missing value for the predictor or for either covariate were excluded from that test.

Within each timepoint, a categorical predictor was tested only if it had at least two observed categories and at least five distinct infants in every category, including the reference category. In addition, a categorical predictor was excluded at a given timepoint if its largest category comprised more than 95% of infants with a non-missing value. Continuous predictors required at least ten distinct infants. Predictor-timepoint combinations reaching an unadjusted P < 0.001 with fewer than three degrees of freedom were included.

### Strain transmission analysis

Phylogenetic distance matrices were extracted from maximum likelihood trees. To define phylogenetic distance cut-offs to identify strain-sharing, we followed a previously published approach^22^. Per each species, inter-individual phylogenetic distances were normalized by their maximum distance. We considered two samples to have the same strain of a species if their normalized phylogenetic distance was equal to or lower than the identified cut-off. These cut-offs were based on the longitudinal birth cohort Lifelines NEXT in which DNA isolation was carried out using same methods and samples were sequenced at the same facility.^57^ We then investigated strain-sharing between infants at any age and maternal strains birth strains.

### Prediction Modelling

To assess whether gut microbiome development can predict necrotizing enterocolitis (NEC) onset, we modelled pre-NEC status (pre-event samples) against gestational-age-comparable samples from infants who never developed NEC (n = 128 infants, 11 pre-NEC, 117 no-NEC). In this model, probiotic species (*S. thermophilus, B. longum* and *B. animalis*) were not removed from the analyses. Log-transformed species abundances were entered into logistic regression, with the two most discriminative taxa selected by univariate AUC ranking. Predictive performance was estimated by leave-one-out cross-validation with the taxa screen repeated inside each fold, so the held-out infant never influenced feature selection. We compared a taxa-only model against a taxa-plus-birthweight model, with birthweight pre-specified and forced into every fold rather than screened. For the odds-ratio plot, the two taxa were fitted in a single birthweight-adjusted model. Given the small number of NEC events, all predictive results should be interpreted as hypothesis-generating.

### Faecal Bile Acid Analysis

For the bile acid analysis, 325 samples (aliquots of the same sample as the faecal microbiome sample) from a total of 112 infants were included. Bile acids (BAs) were quantified from freeze-dried and thoroughly ground stool samples as described before,^66^ with minor modifications. Briefly, 0.5 ml 0.5M NaOH and 1.5 mL alkaline methanol were added to approximately 30 mg of freeze-dried faeces, and the sample was heated at 80 degrees Celsius for 180 minutes. Samples were cooled down and ultrasonicated for 15 minutes, followed by vigorous mixing for an additional 15 minutes and centrifugation at 3000 x g for 10 minutes. Deuterium-labelled internal standards, MeOH and 0.375M HCl were then added to 25 μL of the supernatant and mixed. BAs were subsequently extracted by solid phase extraction using Oasis HLB 96 wells plates (Waters, Milford, MA, USA). Samples were dried under a stream of nitrogen and dissolved in 200 μL 50% methanol. BAs were then quantified by ultra-high performance liquid chromatography with tandem mass spectrometry (UHPLC-MS/MS) using a ACQUITY UPLC system (Waters) coupled to a Xevo TQ-S micro triple quadrupole mass spectrometer (Waters). Faecal BA contents were calculated using the deuterium-labelled internal standards.

Bile acid concentrations were evaluated against compound-specific lower and upper quantification limits to identify unreliable measurements. Values below the lower limit of quantification (LOQ), which ranged from 0.005–0.05 μM depending on the specific bile acid, were considered below the reliable detection range, a default LOQ of 0.05 μM was applied to bile acids without a compound-specific value (see supplemental Table 8). Values above the upper limit of the standard curve (2–40 μM, compound-dependent) or outside the range over which linearity had been confirmed (3–60 μM, compound-dependent) were likewise flagged as outside the reliable quantification range. Bile acid measurements falling outside these compound-specific bounds were treated as outliers and excluded from downstream analysis.

### Bile Salt Hydrolases Gene Analysis

Bile acid–modifying genes were quantified from the same metagenomes using ShortBRED. Reference protein sequences were taken from the non-redundant secondary bile acid production protein catalogue of Yang et al.^29^, comprising bile salt hydrolases (BSH), bile acid–inducible (*bai*) proteins and hydroxysteroid dehydrogenases (HSDH). ShortBRED-specific markers were generated with shortbred_identify.py using UniRef90 (release June 2023) as the reference database and USEARCH for sequence comparison, and the resulting marker set was applied with shortbred_quantify.py to quality-controlled paired-end reads. In total, 729 metagenomes were quantified across 446 markers. Abundances are reported as ShortBRED RPKM, normalised by marker length and library size; markers not detected in a sample were assigned zero. Analyses were restricted to infant samples (*n* = 577 from 133 infants). Two sequenced aliquots of the administered probiotic product were processed identically and served as a positive control for marker identity.

### Statistical analysis of bile acids and bile acid–modifying genes

Faecal bile acid concentrations were treated as compositional data. Zeros were replaced by Bayesian-multiplicative replacement (count zero multiplicative method, zCompositions) and concentrations were centred log-ratio (CLR) transformed per sample. Unconjugated-conjugated ratio was calculated as the summed unconjugated species divided by the summed glyco- and tauro-conjugated species, so higher values indicate greater deconjugation. Since BSH acts on the C-24 amide bond, the three sulphated species are excluded from the ratio and are reported separately. Each CLR coordinate was modelled with a linear mixed-effects model adjusted for postnatal age, with a random intercept per infant to account for repeated sampling; probiotic exposure was modelled as a time-varying, sample-level covariate, so infants sampled before and during supplementation contribute to both strata. Significance was assessed by likelihood-ratio test against the corresponding null model, and *P* values were adjusted by the Benjamini–Hochberg procedure across all 805 phenotype × coordinate tests jointly. The secondary bile acid fraction was calculated from raw concentrations as the summed secondary species divided by the total measured bile acids, logit-transformed, and modelled with a linear mixed model including postnatal age and a random intercept per infant; exposure was tested with a likelihood-ratio test.

Since the BSH marker matrix was sparse, a two-part (hurdle) model was used instead. Markers detected in at least 10% of infant samples were screened (5 of 446). Detection (presence/absence) was modelled by logistic mixed-effects regression and abundance (log₁₀ RPKM, among detected samples only) by linear mixed-effects regression, both adjusted for sequencing depth, DNA concentration and postnatal age (z-scaled) with a random intercept per infant. One marker was detected in no unexposed sample, giving complete separation, detection models were therefore fitted with a weakly informative normal prior on the fixed effects (blme), and detection proportions rather than odds ratios are reported for that marker. P-values were adjusted by Benjamini–Hochberg within each part of the model. To test whether gene carriage was associated with the bile acid phenotype independently of probiotic exposure, CLR coordinates were modelled as a function of marker detection with probiotic exposure retained in both the null and full models (*n* = 325 samples from 116 infants with paired data). Marker species attribution was assessed by testing each species’ CLR abundance against marker detection using the same model structure.

### Data availability

Sample information, timepoint, clinical data, family structure, and quality-trimmed and human-contaminant-free sequencing reads can be found in the European Genome-Phenome Archive (EGA) repository (study ID: EGAS50000001819, dataset-ID: EGAD50000002636) and will be available upon submitting a request using the form provided at https://forms.gle/8KndsbdBcBThdSGC8. Access to the NeoLifeS Mickey Mouse project data will be granted to all qualified researchers and will be governed by the provisions laid out in the Data Access Agreement. This access procedure is in place to ensure that the data is requested solely for research and scientific purposes, in compliance with the informed consent signed by NeoLifeS Mickey Mouse participants. All code used in this study, as well as the Data Access Agreement can be found at: https://github.com/GRONINGEN-MICROBIOME-CENTRE/Mickey_Mouse_Microbiome.

## Acknowledgements

We thank all infants and their parents who participated in the NeoLifes Mickey Mouse study, and the nurses, physicians and research staff of the neonatal intensive care unit of Beatrix Children’s Hospital, University Medical Center Groningen for their help with sample collection and logistics. We thank the staff of the Paediatrics laboratory for their support and Novogene for metagenomic sequencing. We thank the Center for Information Technology of the University of Groningen for support and for access to the Hábrók high-performance computing cluster.

This study was partially funded by a Strong Babies grant awarded to D.H. Klerk (grant number SB-01-2023-4). This research was supported in part by the Dutch Research Council (NWO) through an Aspasia grant awarded to E.M.W. Kooi (grant number 015.016.058). A.Z. Zhernakova is supported by the Netherlands Organization for Scientific Research NWO grants VICI (VI.C.232.074), Gravitation grant ExposomeNL (024.004.017), and the KIC grant KICH1.LWV04.21.01. A.Z. is also supported by the ZonMW ME/CFS grant 10091012110015, EU Horizon Europe Program grant INITIALISE (101094099), and EU Horizon Europe Program grant DarkMatter (“ID-DarkMatter-NCD”, 101136582). The funders had no role in study design, data collection and analysis, decision to publish or preparation of the manuscript.

