## Supplemental Material for "Probiotics Influence Preterm Infant Gut Microbiome Composition and Functionality"

#### Figures

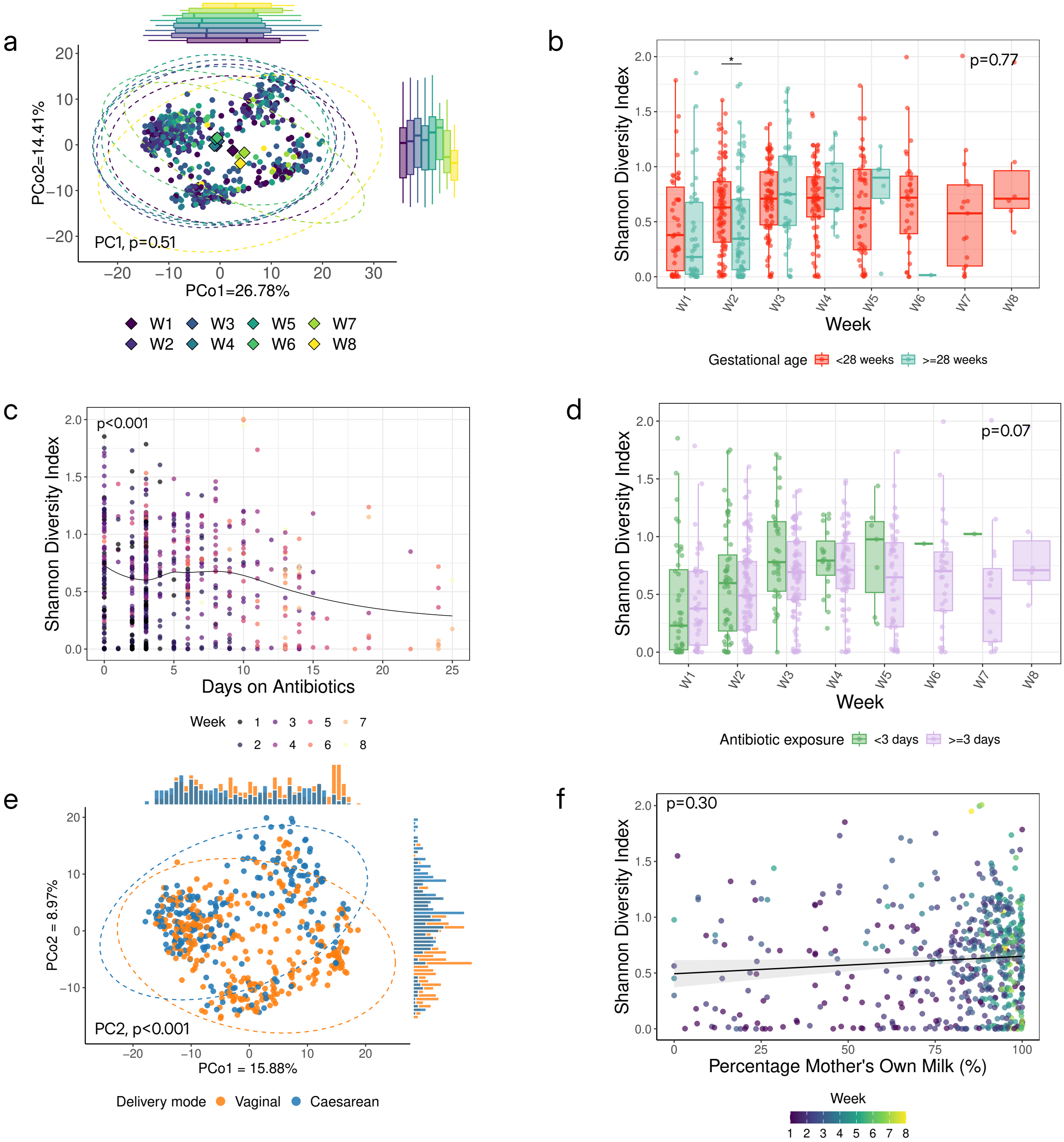


**Supplementary Fig. 1 | Overall gut microbial diversity and composition in preterm infants, and associations with perinatal clinical exposures.** All panels are based on 577 infant faecal samples from 133 preterm infants collected during postnatal weeks 1–8 (W1–W8; n = 87, 161, 126, 93, 55, 32, 17 and 6 samples from 75, 115, 91, 63, 39, 25, 11 and 5 infants), with the probiotic species retained. **a**, PCoA of species-level Aitchison distances coloured by postnatal week. Centroids for each timepoint are shown as diamonds in the respective colours, and dashed ellipses indicate 95% confidence regions for each timepoint, assuming a multivariate t-distribution. The marginal box plots show the distributions of PCo1 and PCo2 per timepoint. Postnatal week was not associated with microbiome composition ($p=0.51$). **b**, Shannon diversity across postnatal weeks, stratified by gestational age at birth (<28 weeks versus ≥28 weeks). Sample sizes (<28, ≥28 weeks) were: 46, 41 (W1); 87, 74 (W2); 81, 45 (W3); 76, 17 (W4); and 49, 6 (W5); W6–W8 contained ≤1 infant born at ≥28 weeks and were not tested. Diversity differed only at week 2 (*FDR = 0.027, two-sided Wilcoxon rank-sum test, Benjamini–Hochberg across the weeks tested) and was not associated with gestational age overall (linear mixed effects model, corrected for DNA concentration, read depth, postnatal age and longitudinal sampling (random intercept)). **c**, Shannon diversity against duration of antibiotic exposure (median 3 days, range 0–25). Diversity decreased with increasing exposure (linear mixed-effects model as in b, effect = −0.033 per day, $P = 3.5 \times 10^{-10}$); the line shows a linear fit with its 95% confidence band. **d**, Shannon diversity across postnatal weeks, stratified by duration of antibiotic exposure (<3 versus ≥3 days). Sample sizes (<3, ≥3 days) were: 44, 43 (W1); 52, 109 (W2); 36, 90 (W3); 19, 74 (W4); and 7, 48 (W5); W6–W8 contained ≤1 sample in one group and were not tested. No week differed after correction (FDR ≥ 0.22), and there was no overall association (linear mixed-effects model as in b, effect = −0.04, $P = 0.41$). **e**, PCoA of species-level Aitchison distances coloured by mode of delivery (vaginal, n = 326 samples from 64 infants; caesarean section, n = 251 samples from 69 infants), with ellipses as in a and marginal histograms of PCo1 and PCo2. Delivery mode was associated with a small proportion of the variation in composition (PERMANOVA, 10,000 permutations, marginal sums of squares, adjusted for sequencing depth, DNA concentration and postnatal age; $R^2$ delivery = 1.7%, $P < 1 \times 10^{-4}$). **f**, Shannon diversity against exposure to mother's own milk (n = 557 samples from 128 infants; median 90%, range 0–100%), showing a non-significant increase with increasing exposure (linear mixed-effects model as in b). In a and e, each point represents one sample and axes are labelled with the percentage of variance explained (PCo1 15.9%, PCo2 9.0%). In b and d, the box plots show the median (centre line), IQR (box limits) and 1.5 × IQR (whiskers), and each point represents one sample.

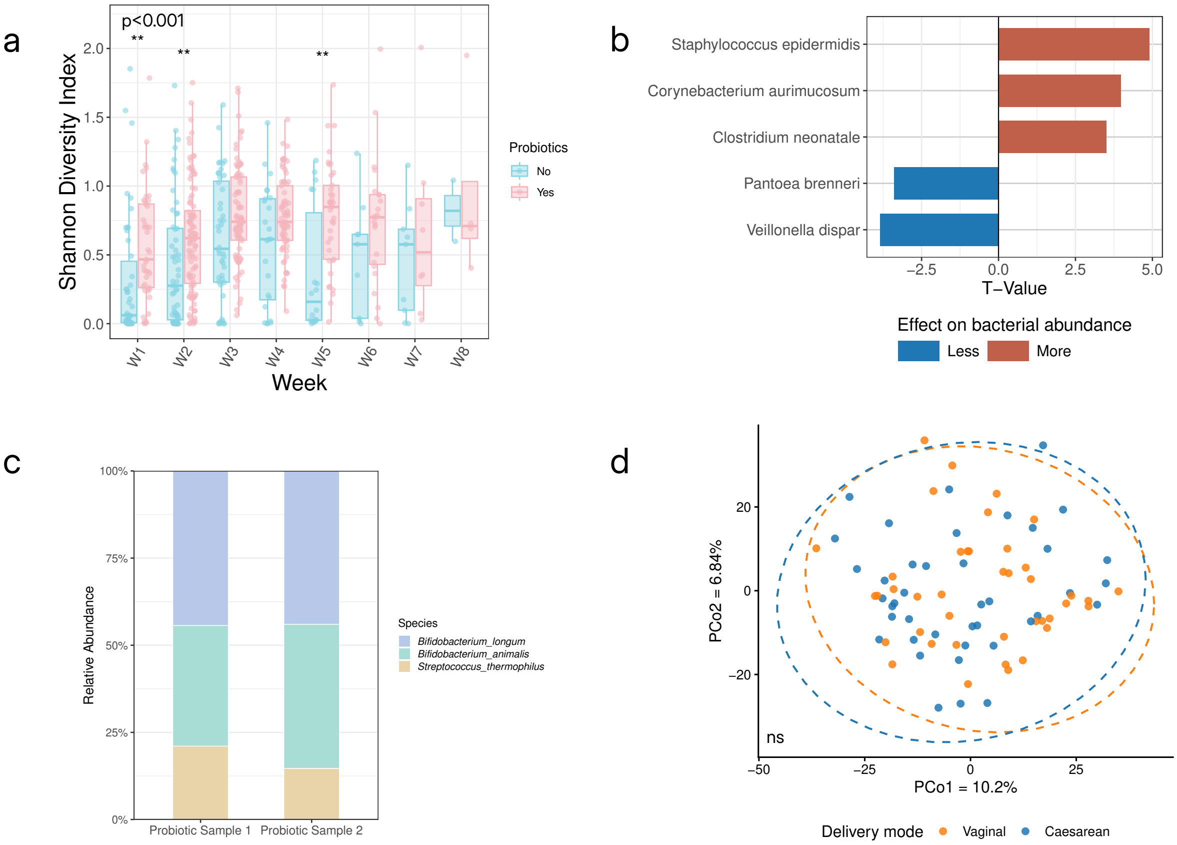


**Supplementary Fig. 2 | Probiotic supplementation, the probiotic product and the maternal gut microbiome. a**, Shannon diversity across postnatal weeks (W1–W8) by probiotic exposure at the time of sampling, calculated after removal of the three probiotic species (B. longum, B. animalis and S. thermophilus), so that it reflects the remaining community ($n = 577$ samples from 133 infants; exposed, 368 samples from 84 infants; unexposed, 209 samples from 64 infants). Sample sizes (unexposed, exposed) were: 46, 41 (W1); 57, 104 (W2); 44, 82 (W3); 24, 69 (W4); 18, 37 (W5); 9, 23 (W6); and 9, 8 (W7); W8 (2, 4) was not tested. Diversity differed at timepoints one, two and five after correction (linear mixed-effects model with correction for postnatal age, sequencing depth and DNA concentration and a random intercept per infant). **b**, t-Values of the five species whose CLR-transformed abundance was associated with probiotic exposure, after removal of the probiotic species from the analysis (linear mixed-effects models as in a; $FDR < 0.05$, Benjamini–Hochberg across 5,915 species × variable tests). Three species were more abundant with probiotic exposure (S. epidermidis, C. aurimucosum and C. neonatale) and two less abundant (V. dispar and P. brenneri). **c**, Bacterial composition of the probiotic product, quantified by metagenomic sequencing of two sachets. Each sachet comprised almost exclusively the three administered species (B. longum 44.4% and 44.0%, B. animalis 34.6% and 41.3%, S. thermophilus 21.1% and 14.7%). **d**, PCoA of species-level Aitchison distances of the maternal gut microbiome, coloured by mode of delivery (vaginal, $n = 41$; caesarean section, $n = 41$; 453 of 1,577 species detected above 0.01% in $\geq 5$ mothers). Dashed ellipses indicate 95% confidence regions for each group, assuming a multivariate t-distribution, and marginal histograms show the distributions of PCo1 and PCo2. Maternal gut microbiome composition did not differ by mode of delivery (PERMANOVA, 10,000 permutations, marginal sums of squares; $R^2$ delivery = 1.5%, $P = 0.11$). In a, each point represents one sample and the box plots show the median (centre line), IQR (box limits) and 1.5 × IQR (whiskers).

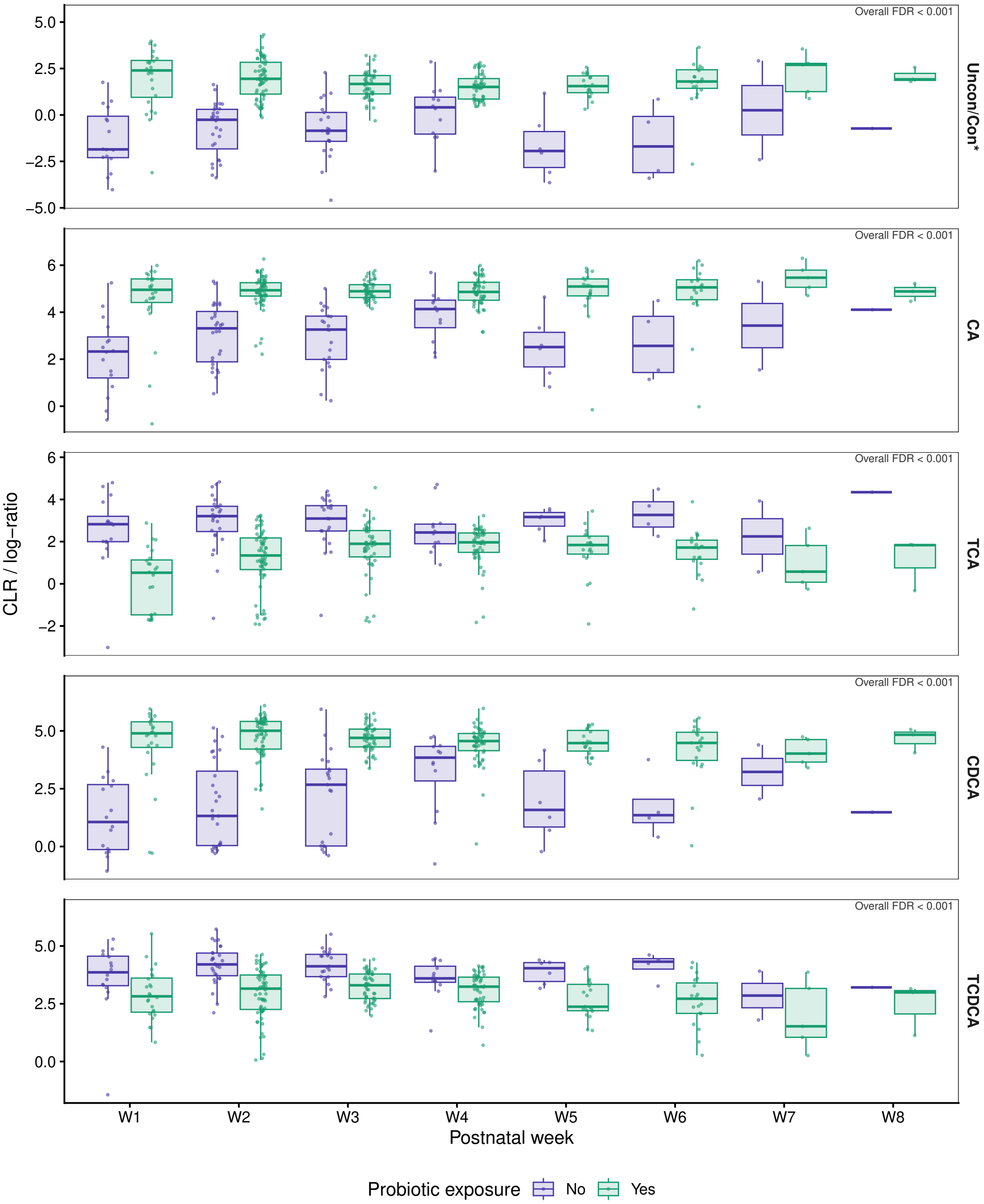


**Supplementary Fig. 3 | Faecal bile acid profiles by probiotic exposure across postnatal weeks.** Centred log-ratio (CLR) transformed faecal bile acid abundances in probiotic-exposed and unexposed infants, shown for the log-ratio of summed unconjugated to summed conjugated bile acids (Uncon/Con) and four primary bile acids, split by postnatal week (W1–W8). Bile acids were quantified in 325 samples from 116 infants; 22 species were measured and centred log-ratio transformed after Bayesian-multiplicative zero replacement, giving 22 coordinates plus the unconjugated-to-conjugated log-ratio. Sample sizes (unexposed, exposed) were: 16, 24 (W1); 28, 64 (W2); 21, 50 (W3); 12, 51 (W4); 6, 19 (W5); and 4, 19 (W6); W7 (2, 5) and W8 (1, 3) were not tested. Probiotic exposure was associated with the five coordinates in 29 of

30 week × coordinate tests (two-sided Wilcoxon rank-sum test, $FDR < 0.05$, Benjamini–Hochberg across all coordinate × week comparisons; the exception was taurocholic acid at week 4, $FDR = 0.053$). FDR values shown on the panels are from the overall linear mixed-effects models in Fig. 1e, which adjust for postnatal age and include a random intercept per infant, with Benjamini–Hochberg correction across all 805 phenotype × coordinate tests. Each point represents one sample, and the box plots show the median (centre line), IQR (box limits) and 1.5 × IQR (whiskers).

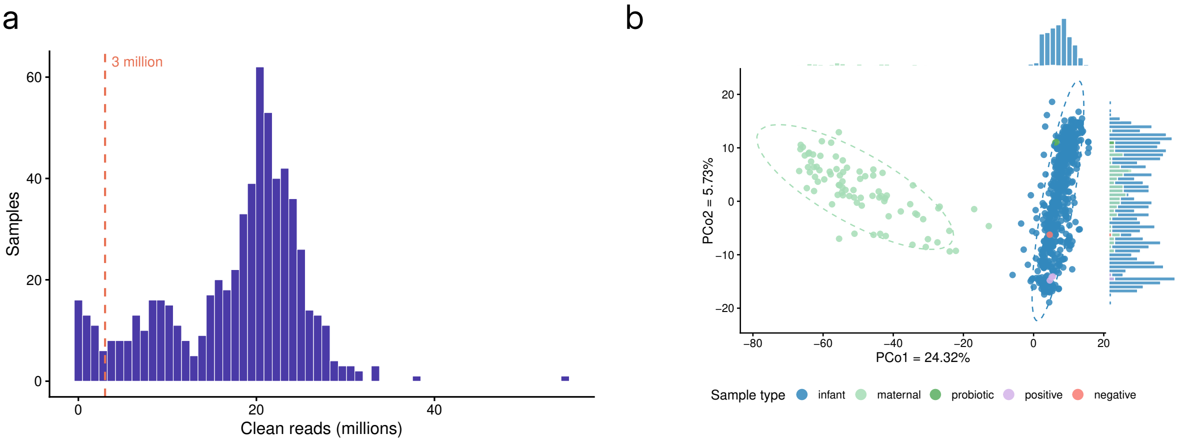


**Supplementary Fig. 4 | Sequencing depth and composition of all sample types. a**, Distribution of clean read counts across all 636 sequenced infant samples before quality filtering (median 19.9 million, range 0–54.7 million). The dashed line marks the 3 million read cut-off applied during data cleaning. See supplementary table 7 for full sample selection pipeline. **b**, PCoA of species-level Aitchison distances for all 665 sequenced samples with a taxonomic profile, coloured by sample type (infant, $n = 577$; maternal, $n = 82$; probiotic product, $n = 2$; positive control, $n = 3$; negative control, $n = 1$), based on 528 of 1,577 species detected above 0.01% relative abundance in at least 5 samples. Dashed ellipses indicate 95% confidence regions, assuming a multivariate t-distribution, and are shown for the infant and maternal groups only; marginal histograms show the distributions of PCo1 and PCo2.

### Tables

**Supplemental Table 1.** Clinical characteristics divided by probiotic exposures

| | **Probiotic exposure** | | | |
|---|---|---|---|---|
| **Clinical variable** | **Full cohort,** n = 133[1] | **No probiotics** n = 49[1] | **Probiotics** n = 84[1] | **p-value**[2] |
| Maternal age at birth (years) | 29.6 (21.8–40.3) | 30.7 (22.7–39.2) | 28.9 (21.8–40.3) | 0.21 |
| Maternal antibiotic use | 47 (36%) | 19 (40%) | 28 (34%) | 0.45 |
| Maternal infections | 12 (9.2%) | 5 (11%) | 7 (8.3%) | 0.75 |
| Maternal group B streptococci | 19 (16%) | 9 (21%) | 10 (13%) | 0.20 |
| Antenatal corticosteroids (completed course) | 78 (66%) | 32 (74%) | 46 (61%) | 0.16 |
| Placental lesions *(n=91)* | 81 (61%) | 25 (51%) | 56 (67%) | 0.10 |
| Preeclampsia or HELLP | 19 (15%) | 8 (17%) | 11 (13%) | 0.61 |
| Prolonged rupture of membranes | 32 (29%) | 15 (39%) | 17 (24%) | 0.12 |
| Twin birth | 44 (33%) | 18 (37%) | 26 (31%) | 0.57 |
| Delivery mode (cesarean) | 69 (52%) | 26 (53%) | 43 (51%) | 0.86 |
| **Gestational age (weeks)** | **27.86 (23.86–32.57)** | **28.86 (23.86–30.71)** | **27.71 (24.14–32.57)** | **0.004** |
| **Birth weight (grams)** | **1,000 (550–1,810)** | **1,150 (600–1,810)** | **955 (550–1,760)** | **0.008** |
| Sex (male) | 61 (46%) | 21 (43%) | 40 (48%) | 0.72 |
| Small for gestational age (<p10) | 36 (27%) | 12 (24%) | 24 (29%) | 0.69 |
| Large for gestational age | 7 (5.3%) | 3 (6.1%) | 4 (4.8%) | 0.71 |
| Fetal growth restriction | 41 (31%) | 14 (29%) | 27 (32%) | 0.70 |
| Apgar score at 1 minute | 6 (1–10) | 6 (1–9) | 5 (1–10) | 0.81 |
| Apgar score at 5 minutes | 7 (2–10) | 8 (3–9) | 7 (2–10) | 0.50 |
| Duration of NICU admission (days) | 25 (7–112) | 22 (8–112) | 25 (7–78) | 0.84 |
| **Duration of parenteral nutrition (days)** | **7 (3–49)** | **8 (4–49)** | **7 (3–18)** | **<0.001** |
| **Time to full enteral feeding (days)** | **8.0 (4.0–21.0)** | **9.0 (4.0–21.0)** | **8.0 (6.0–19.0)** | **0.009** |
| Mother's own milk received (%) | 84 (0–100) | 81 (0–100) | 86 (7–100) | 0.64 |
| Antibiotics in first 48 h | 96 (72%) | 36 (73%) | 60 (71%) | 0.84 |
| Days of antibiotic treatment | 3 (0–25) | 3 (0–25) | 3 (0–24) | 0.34 |
| Any antibiotic treatment | 101 (76%) | 38 (78%) | 63 (75%) | 0.83 |
| **Days of probiotics use** | **8 (0–48)** | **0 (0–0)** | **19 (1–48)** | **<0.001** |
| Surgery | 5 (3.8%) | 3 (6.1%) | 2 (2.4%) | 0.36 |
| Necrotizing enterocolitis, Bell's stage | | | | 0.91 |
| 2a | 5 (38%) | 3 (38%) | 2 (40%) | |
| 2b | 3 (23%) | 2 (25%) | 1 (20%) | |
| 3a | 1 (7.7%) | 0 (0%) | 1 (20%) | |
| 3b | 2 (15%) | 2 (25%) | 0 (0%) | |
| Spontaneous intestinal perforation | 2 (1.5%) | 1 (2.0%) | 1 (1.2%) | >0.99 |
| Culture-proven sepsis | 27 (20%) | 9 (18%) | 18 (21%) | 0.82 |
| Patent ductus arteriosus | 47 (35%) | 15 (31%) | 32 (38%) | 0.45 |
| PDA, clinically significant | 21 (16%) | 9 (18%) | 12 (14%) | 0.62 |
| **Intraventricular hemorrhage** | **46 (35%)** | **23 (47%)** | **23 (27%)** | **0.025** |
| Mortality | 7 (5.3%) | 2 (4.1%) | 5 (6.0%) | >0.99 |

[1] Median (range) for continuous variables; n (%) for categorical variables.

[2] Wilcoxon rank sum test; Fisher's exact test

**Supplemental Table 2.** Maternal exposures

| **Maternal exposure** | **Mothers**, N = 71[1] |
| --- | --- |
| Education level | |
| Low (LBO/VMBO) | 1 (1.4%) |
| Lower-middle (MAVO/MBO-kort) | 1 (1.4%) |
| Medium (MBO) | 27 (39%) |
| Medium-high (HAVO/VWO) | 3 (4.3%) |
| High (HBO) | 29 (41%) |
| University (WO) | 9 (13%) |
| Alcohol in the past 12 months | |
| No | 47 (67%) |
| Yes | 23 (33%) |
| Smoking (currently) | |
| No | 60 (86%) |
| Yes | 10 (14%) |
| Cigarettes per day (smokers only) | 6.5 (0.0–12.0) |
| Vegetarian diet | 1 (1.4%) |

[1]n (%) for categorical variables; median (range) for continuous.

**Supplementary Table 3.** Faecal bile acid species and the unconjugated-to-conjugated ratio in relation to probiotic exposure.

| Bile acid | Conjugation class | β (95% CI) | P value | FDR |
|---|---|---|---|---|
| Unconjugated : conjugated | Summary | 2.61 (2.29 to 2.93) | $3.0 \times 10^{-36}$ | $2.4 \times 10^{-33}$ |
| CDCA | Unconjugated | 2.66 (2.29 to 3.02) | $4.5 \times 10^{-32}$ | $1.2 \times 10^{-29}$ |
| CA | Unconjugated | 1.86 (1.60 to 2.12) | $4.4 \times 10^{-29}$ | $8.9 \times 10^{-27}$ |
| HCA | Unconjugated | 1.74 (1.34 to 2.14) | $1.9 \times 10^{-15}$ | $2.6 \times 10^{-13}$ |
| DCA | Unconjugated | 0.58 (0.37 to 0.79) | $2.3 \times 10^{-7}$ | $1.0 \times 10^{-5}$ |
| HDCA | Unconjugated | 0.45 (0.20 to 0.71) | $6.9 \times 10^{-4}$ | 0.010 |
| LCA | Unconjugated | 0.32 (0.06 to 0.59) | 0.018 | 0.112 |
| UDCA | Unconjugated | -0.47 (-1.00 to 0.06) | 0.108 | 0.354 |
| GCA | Glyco-conjugated | -1.80 (-2.23 to -1.38) | $3.3 \times 10^{-15}$ | $3.8 \times 10^{-13}$ |
| GHDCA | Glyco-conjugated | 0.41 (0.31 to 0.52) | $2.7 \times 10^{-12}$ | $2.4 \times 10^{-10}$ |
| GUDCA | Glyco-conjugated | 0.46 (0.33 to 0.58) | $1.5 \times 10^{-10}$ | $1.0 \times 10^{-8}$ |
| GCDCA | Glyco-conjugated | -0.85 (-1.14 to -0.57) | $2.3 \times 10^{-8}$ | $1.1 \times 10^{-6}$ |
| GDCA | Glyco-conjugated | 0.32 (0.19 to 0.45) | $3.0 \times 10^{-6}$ | $1.2 \times 10^{-4}$ |
| GLCA | Glyco-conjugated | 0.31 (0.17 to 0.44) | $1.7 \times 10^{-5}$ | $5.1 \times 10^{-4}$ |
| TUDCA | Tauro-conjugated | 0.44 (0.35 to 0.53) | $7.9 \times 10^{-17}$ | $1.3 \times 10^{-14}$ |
| TCA | Tauro-conjugated | -1.55 (-1.93 to -1.17) | $6.6 \times 10^{-14}$ | $6.6 \times 10^{-12}$ |
| TDCA | Tauro-conjugated | 0.45 (0.33 to 0.57) | $1.7 \times 10^{-11}$ | $1.4 \times 10^{-9}$ |
| TCDCA | Tauro-conjugated | -0.91 (-1.19 to -0.64) | $7.5 \times 10^{-10}$ | $4.3 \times 10^{-8}$ |
| TLCA | Tauro-conjugated | -0.48 (-0.77 to -0.18) | 0.003 | 0.031 |
| THDCA | Tauro-conjugated | 0.00 (-0.15 to 0.15) | 0.990 | 0.995 |
| TLCA-3S | Sulfated | -3.35 (-3.79 to -2.92) | $1.9 \times 10^{-35}$ | $7.6 \times 10^{-33}$ |
| GLCA-3S | Sulfated | -1.14 (-1.50 to -0.79) | $8.3 \times 10^{-10}$ | $4.5 \times 10^{-8}$ |
| LCA-3S | Sulfated | 1.35 (0.92 to 1.77) | $2.5 \times 10^{-9}$ | $1.2 \times 10^{-7}$ |

Linear mixed models of centred log-ratio (CLR)-transformed bile acid concentrations, with postnatal age as a covariate and a random intercept per infant. Unconjugated : conjugated is the natural logarithm of the summed unconjugated bile acids divided by the summed glyco- and tauro-conjugated bile acids; sulfated species were excluded from this ratio because they are not bile salt hydrolase substrates. P values are from likelihood-ratio tests. n = 325 samples from 116 infants. Probiotic exposure is time-varying, so an infant can contribute samples to both exposure groups. All models converged, with no singular or rank-deficient fits. Abbreviations: CA, cholic acid; CDCA, chenodeoxycholic acid; DCA, deoxycholic acid; HCA, hyocholic acid; HDCA, hyodeoxycholic acid; LCA, lithocholic acid; UDCA, ursodeoxycholic acid. Prefix G, glyco-conjugated; prefix T, tauro-conjugated; suffix -3S, 3-O-sulfate. CI, confidence interval; CLR, centred log-ratio; FDR, false discovery rate.

**Supplemental Table 4.** Clinical characteristics divided by delivery mode

| | **Delivery mode** | | | |
|---|---|---|---|---|
| **Clinical variable** | **Full cohort**, N = 133[1] | **Vaginal** N = 64[1] | **Cesarean** N = 69[1] | **p-value**[2] |
| Maternal age at birth (years) | 29.6 (21.8–40.3) | 28.8 (22.4–39.2) | 29.8 (21.8–40.3) | 0.12 |
| **Maternal antibiotic use** | **47 (36%)** | **29 (46%)** | **18 (27%)** | **0.029** |
| Maternal infections | 12 (9.2%) | 6 (9.5%) | 6 (8.8%) | >0.99 |
| Maternal group B streptococci | 19 (16%) | 10 (16%) | 9 (15%) | >0.99 |
| Time from birth to maternal microbiome sample (days) | 4 (−31–19) | 4 (−31–19) | 5 (−4–18) | 0.32 |
| Antenatal corticosteroids (completed course) | 78 (66%) | 36 (63%) | 42 (68%) | 0.70 |
| Placental lesions *(n=91)* | 92 (69%) | 43 (67%) | 49 (71%) | 0.71 |
| **Placental weight (g)** | **230 (123–400)** | **245 (135–400)** | **210 (123–330)** | **0.017** |
| **Placental hypoplasia (weight <p10)** | **23 (25%)** | **1 (2.3%)** | **22 (45%)** | **<0.001** |
| **Maternal vascular malperfusion** | **43 (47%)** | **11 (26%)** | **32 (65%)** | **<0.001** |
| **Fetal vascular malperfusion** | | | | **0.008** |
| None | 70 (76%) | 38 (88%) | 32 (65%) | |
| Low grade | 10 (11%) | 4 (9.3%) | 6 (12%) | |
| High grade | 12 (13%) | 1 (2.3%) | 11 (22%) | |
| **Chorioamnionitis** | | | | **0.002** |
| None | 55 (60%) | 18 (42%) | 37 (76%) | |
| Maternal response only | 8 (8.7%) | 4 (9.3%) | 4 (8.2%) | |
| Maternal and fetal response | 29 (32%) | 21 (49%) | 8 (16%) | |
| Chorangiosis | | | | >0.99 |
| None | 88 (96%) | 41 (95%) | 47 (96%) | |
| Segmental | 4 (4.3%) | 2 (4.7%) | 2 (4.1%) | |
| Villitis of unknown aetiology | | | | 0.24 |
| None | 88 (96%) | 43 (100%) | 45 (92%) | |
| Low grade | 3 (3.3%) | 0 (0%) | 3 (6.1%) | |
| High grade | 1 (1.1%) | 0 (0%) | 1 (2.0%) | |
| Increased nucleated fetal erythrocytes | 9 (9.8%) | 2 (4.7%) | 7 (14%) | 0.17 |
| **Preeclampsia or HELLP** | **19 (15%)** | **1 (1.6%)** | **18 (26%)** | **<0.001** |
| Prolonged rupture of membranes | 32 (29%) | 22 (37%) | 10 (20%) | 0.059 |
| Twin birth | 44 (33%) | 24 (38%) | 20 (29%) | 0.36 |
| **Gestational age (weeks)** | **27.86 (23.86–32.57)** | **27.21 (23.86–30.00)** | **28.57 (25.00–32.57)** | **<0.001** |
| Birth weight (grams) | 1,000 (550–1,810) | 1,030 (600–1,810) | 970 (550–1,540) | 0.15 |
| Sex (male) | 61 (46%) | 26 (41%) | 35 (51%) | 0.30 |
| **Small for gestational age (<p10)** | **36 (27%)** | **4 (6.3%)** | **32 (46%)** | **<0.001** |
| Large for gestational age | 7 (5.3%) | 5 (7.8%) | 2 (2.9%) | 0.26 |
| **Fetal growth restriction** | **41 (31%)** | **6 (9.4%)** | **35 (51%)** | **<0.001** |
| Apgar score at 1 minute | 6 (1–10) | 6 (1–10) | 5 (1–9) | 0.92 |
| Apgar score at 5 minutes | 7 (2–10) | 7 (2–10) | 7 (3–10) | 0.49 |
| Duration of NICU admission (days) | 25 (7–112) | 29 (7–112) | 23 (9–78) | 0.48 |
| Duration of parenteral nutrition (days) | 7 (3–49) | 7 (3–19) | 7 (4–49) | 0.82 |
| Time to full enteral feeding, from birth (days) | 10.0 (7.0–39.0) | 10.0 (7.0–39.0) | 11.0 (7.0–35.0) | 0.13 |
| Time to full enteral feeding (days) | 8.0 (4.0–21.0) | 8.0 (4.0–19.0) | 8.0 (6.0–21.0) | 0.91 |
| Mother's own milk received (%) | 84 (0–100) | 88 (1–100) | 80 (0–100) | 0.025 |
| **Antibiotics in first 48 h** | **96 (72%)** | **61 (95%)** | **35 (51%)** | **<0.001** |

| | | **Delivery mode** | | |
|---|---|---|---|---|
| **Clinical variable** | **Full cohort**,<br>N = 133[1] | **Vaginal**<br>N = 64[1] | **Cesarean**<br>N = 69[1] | **p-value**[2] |
| **Days of antibiotic treatment** | **3 (0–25)** | **4 (0–25)** | **3 (0–19)** | **0.005** |
| **Any antibiotic treatment** | **101 (76%)** | **61 (95%)** | **40 (58%)** | **<0.001** |
| Probiotic exposure (ever received) | 84 (63%) | 41 (64%) | 43 (62%) | 0.86 |
| Days of probiotics use | 8 (0–48) | 14 (0–47) | 7 (0–48) | 0.15 |
| Surgery | 5 (3.8%) | 3 (4.7%) | 2 (2.9%) | 0.67 |
| Necrotizing enterocolitis, Bell's stage | | | | >0.99 |
| 2a | 5 (38%) | 2 (33%) | 3 (43%) | |
| 2b | 3 (23%) | 1 (17%) | 2 (29%) | |
| 3a | 1 (7.7%) | 1 (17%) | 0 (0%) | |
| 3b | 2 (15%) | 1 (17%) | 1 (14%) | |
| Spontaneous intestinal perforation | 2 (1.5%) | 0 (0%) | 2 (2.9%) | 0.50 |
| Culture-proven sepsis | 27 (20%) | 14 (22%) | 13 (19%) | 0.67 |
| Patent ductus arteriosus | 47 (35%) | 25 (39%) | 22 (32%) | 0.47 |
| PDA, clinically significant | 21 (16%) | 14 (22%) | 7 (10%) | 0.095 |
| Intraventricular haemorrhage | 46 (35%) | 26 (41%) | 20 (29%) | 0.20 |
| Mortality | 7 (5.3%) | 4 (6.3%) | 3 (4.3%) | 0.71 |

[1]Median (range) for continuous variables; n (%) for categorical variables. Placental pathology was assessed in 92 of 133 pregnancies; percentages for those rows refer to the assessed subset.

[2]Wilcoxon rank sum exact test; Fisher's exact test; Wilcoxon rank sum test

**Supplemental Table 5.** Clinical characteristics for infants and mothers colonized by *E. coli*, showing signs of strain sharing.

| Clinical variable | **Infant-mother pairs both colonized by *E. coli***, N = 25[1] | **No strain sharing**, N = 15[1] | **Strain sharing**, N = 10[1] | **p-value**[2] |
| --- | --- | --- | --- | --- |
| Maternal age at birth (years) | 27.6 (22.4–38.0) | 27.2 (22.7–35.3) | 28.8 (22.4–38.0) | 0.8 |
| Maternal antibiotic use | 15 (63%) | 8 (57%) | 7 (70%) | 0.7 |
| Maternal infections | 4 (17%) | 2 (14%) | 2 (20%) | >0.9 |
| Maternal group B streptococci | 10 (42%) | 7 (50%) | 3 (30%) | 0.4 |
| Antenatal corticosteroids (completed course) | 15 (71%) | 11 (85%) | 4 (50%) | 0.15 |
| Placental abnormalities | 12 (48%) | 7 (47%) | 5 (50%) | >0.9 |
| Preeclampsia or HELLP | 3 (13%) | 3 (21%) | 0 (0%) | 0.2 |
| Prolonged rupture of membranes | 5 (23%) | 4 (33%) | 1 (10%) | 0.3 |
| Twin birth | 11 (44%) | 6 (40%) | 5 (50%) | 0.7 |
| Delivery mode (cesarean) | 9 (36%) | 6 (40%) | 3 (30%) | 0.7 |
| Gestational age (weeks) | 27.86 (24.14–29.86) | 27.86 (24.14–29.86) | 28.07 (24.29–29.14) | 0.7 |
| Birth weight (grams) | 1,050 (690–1,760) | 1,080 (690–1,760) | 1,050 (756–1,290) | >0.9 |
| Sex (male) | 11 (44%) | 4 (27%) | 7 (70%) | 0.049 |
| Small for gestational age (<p10) | 4 (16%) | 3 (20%) | 1 (10%) | 0.6 |
| Large for gestational age | 1 (4.0%) | 1 (6.7%) | 0 (0%) | >0.9 |
| Fetal growth restriction | 3 (12%) | 3 (20%) | 0 (0%) | 0.3 |
| Apgar score at 1 minute | 5 (1–10) | 6 (2–10) | 4 (1–8) | 0.3 |
| Apgar score at 5 minutes | 7 (3–10) | 7 (3–10) | 7 (4–9) | 0.6 |
| Duration of NICU admission (days) | 23 (7–112) | 20 (7–63) | 28 (15–112) | 0.5 |
| Duration of parenteral nutrition (days) | 7 (4–14) | 7 (4–14) | 7 (6–12) | >0.9 |
| Time to full enteral feeding, from birth (days) | 10.0 (7.0–39.0) | 10.0 (7.0–35.0) | 9.5 (7.0–39.0) | 0.6 |
| Time to full enteral feeding (days) | 8.0 (6.0–15.0) | 7.0 (6.0–15.0) | 9.0 (6.0–11.0) | 0.4 |
| Mother's own milk received (%) | 82 (11–100) | 83 (55–96) | 62 (11–100) | 0.6 |
| Antibiotics in first 48 h | 19 (76%) | 11 (73%) | 8 (80%) | >0.9 |
| Days of antibiotic treatment | 8 (0–25) | 8 (0–14) | 5 (0–25) | 0.9 |
| Any antibiotic treatment | 20 (80%) | 12 (80%) | 8 (80%) | >0.9 |
| Probiotics | 16 (64%) | 8 (53%) | 8 (80%) | 0.2 |
| Days of probiotics use | 10 (0–46) | 3 (0–46) | 18 (0–42) | 0.2 |
| Surgery | 0 (0%) | 0 (0%) | 0 (0%) | >0.9 |
| Necrotizing enterocolitis | 0 (NA%) | 0 (NA%) | 0 (NA%) | >0.9 |
| Spontaneous intestinal perforation | 0 (0%) | 0 (0%) | 0 (0%) | >0.9 |
| Culture-proven sepsis | 6 (24%) | 3 (20%) | 3 (30%) | 0.7 |
| Patent ductus arteriosus | 11 (44%) | 5 (33%) | 6 (60%) | 0.2 |
| PDA, clinically significant | 6 (24%) | 2 (13%) | 4 (40%) | 0.2 |
| Intraventricular haemorrhage | 12 (48%) | 7 (47%) | 5 (50%) | >0.9 |
| Mortality | 0 (0%) | 0 (0%) | 0 (0%) | >0.9 |

[1]Median (range) for continuous; n (%) for categorical. Wilcoxon rank-sum / Fisher's exact. Results are exploratory given small group sizes.

[2]Wilcoxon rank sum exact test; Fisher's exact test; Wilcoxon rank sum test

**Supplementary Table 6**. Clinical data and Definitions

| Variable | Definition |
| --- | --- |
| Admission time | Time elapsed (in hours) between NICU admission and discharge. |
| Antibiotic sample | Days of antibiotic treatment from birth until collection of the fecal sample. |
| Apgar 1, apgar 5 | Apgar scores at 1 and 5 minutes after birth, ranging from 0–10. |
| Birth weight | Birth weight in grams. |
| Delivery mode | Mode of delivery, vaginal or cesarian |
| Foetal growth restriction | Foetal growth restriction, defined as the abdominal circumference < 3rd percentile, estimated foetal weight < 3rd percentile on ultrasound and absent end-diastolic flow in the umbilical artery measured using doppler. |
| Gestational age | Exact gestational age at birth (in weeks and days, in decimal form). |
| Inotropics | The number of days the infant was on inotropic support (e.g., dopamine) from birth until the day of sample collection. |
| Maternal antibiotics | Whether the mother received antibiotics at any point during pregnancy or delivery excluding single dose antibiotics given as prophylaxis during a cesarian section. |
| Maternal infection | Any known maternal bacterial or viral infection during pregnancy or delivery. |
| Maternal viral infection | Known maternal viral infection during pregnancy or delivery (e.g., CMV, HSV, SARS-CoV-2). |
| MOM total | Total volume of mother’s milk received from birth until the day of sample collection, in mL. |
| MOM percentage | Percentage of total enteral feeds that consisted of mother’s own milk, from birth until the day of sample collection. |
| Mortality | Infant death during NICU stay in the first eight weeks after birth |
| Maternal beta haemolytic | Maternal infection with beta-hemolytic streptococcus. |
| Multiple gestation | Multiple gestation (twin or triplet) |
| NEC | Diagnosis of necrotizing enterocolitis (NEC), Bell’s stage II or higher. Presence of NEC was confirmed by a neonatologist and/or pediatric surgeon based on pneumatosis intestinalis and/or portal venous gas on the abdominal X-ray in combination with clinical symptoms, or through the pathology report in case of surgical treatment. |
| NEC Bell’s stage | NEC severity using Bell staging (I–III). |
| Significant PDA | Clinical signs or diagnostic evidence of patent ductus arteriosus (PDA). |
| PE or HELLP | Presence of maternal preeclampsia or HELLP syndrome (Hemolysis, Elevated Liver enzymes, Low Platelets). |
| PIVH | Peri-intraventricular hemorrhage: bleeding into the brain’s ventricular system, classified as either left or right hemisphere, from stage I through IV. |
| Placental laesions | Placental abnormalities found in the placental pathology report. |
| Postnatal age | Infant age in days at time of sampling. |
| Probiotic sample | The amount of days of probiotic administration before collection of the fecal sample. |
| Probiotics | Indicates whether probiotics were administered during the NICU stay. |

| | |
| --- | --- |
| Prolonged rupture of membranes | Prolonged rupture of membranes (>24 hours before delivery). |
| Prostaglandin | The amount of days of prostaglandin treatment before collection of the fecal sample. |
| RBC transfusion | Red blood cell transfusion within the first 48 hours after birth. |
| Sedatives | The amount of days receiving sedative medication before collection of the fecal sample. |
| Sepsis | Sepsis, defined as a causative agent found in blood cultures of the infant. |
| Sex | Infant’s sex |
| Small for gestational age | Small for gestational age: birth weight below the 10th percentile for gestational age. |
| SIP | Spontaneous intestinal perforation, defined based on the pathology report after surgical treatment. |
| TPN | Total number of days the infant received total parenteral nutrition (TPN). |
| Transfusion | The amount of red blood cell transfusions received by the infant before collection of the fecal sample. |
| Ventilation | The number of days the infant was on invasive ventilatory support before collection of the fecal sample. |
| Week | Postnatal week at the time of fecal sample collection. |

**Supplemental Table 7.** Sample selection and quality-control workflow.

**Samples collected**

| Category | n |
|---|---|
| Infant fecal samples collected (152 infants) | 659 |
| Maternal fecal samples collected (85 mothers)[a] | 87 |
| **Subtotal — fecal samples collected** | **746** |
| Negative controls (sterile water) | 6 |
| Positive controls (ZymoBIOMICS standard) | 3 |
| Probiotic sachets (NeoBiomics) | 2 |
| **Total sent for sequencing** | **757** |

**Excluded samples**

| Step | Exclusion criterion | Infant | Maternal | Controls | Removed | Remaining |
|---|---|---|---|---|---|---|
| 1 | Pre-library QC failure (DNA $< 0.1$ ng/µL)[b] | 18 | 0 | 5 | 23 | 734 |
| 2 | Clean reads $< 3$ million[c] | 46 | 0 | 0 | 46 | 688 |
| 3 | Duplicate samples (same collection day) | 5 | 2 | 0 | 7 | 681 |
| 4 | Far from infant/maternal cluster (suspected mislabeling)[d] | 9 | 3 | 0 | 12 | 669 |
| 5 | Meconium (black-colored stool on visual inspection) | 4 | 0 | 0 | 4 | 665 |
| | **Final dataset** | | | | | **665** |

***Final dataset composition***

| Category | n |
|---|---|
| Infant stool samples (from 133 of 152 infants)[e] | 577 |
| Maternal stool samples (from 82 of 85 mothers) | 82 |
| Negative control (retained)[b] | 1 |
| Positive controls | 3 |
| Probiotic controls | 2 |
| **Total** | **665** |

[a] 85 mothers contributed 87 samples; two mothers provided a same-day duplicate, both removed at step 3.

[b] All six negative controls failed pre-library QC. One was retained and sequenced despite failing, as a contamination screen (see Results); the other five were removed, giving 23 samples removed at this step from 24 failures.

[c] Cutoff set from the clean-read histogram (Supplemental Figure 1); median read depth 20,022,454. The retained negative control was exempt from this cutoff.

[d] Samples falling outside the ordination ellipse, distant from their infant or maternal cluster.

[e] 18 infants and 3 mothers retained no samples after filtering and are not represented in the final dataset.

**Supplemental Table 8.** Bile Acid Quantification Limits

| Standard | Full name | Type | Internal standard | LOQ (µM) |
| --- | --- | --- | --- | --- |
| GLCA-3S | Glycolithocholic acid 3-sulfate | Secondary | D4-GLCA-3S | 0.005 |
| TLCA-3S | Taurolithocholic acid 3-sulfate | Secondary | D4-TLCA-3S | 0.01 |
| LCA | Lithocholic acid | Secondary | D4-LCA | 0.01 |
| UDCA | Ursodeoxycholic acid | Secondary | D4-UDCA | 0.05 |
| HDCA | Hyodeoxycholic acid | Secondary | D4-HDCA | 0.05 |
| CDCA | Chenodeoxycholic acid | Primary | D4-CDCA | 0.05 |
| DCA | Deoxycholic acid | Secondary | D5-DCA | 0.05 |
| CA | Cholic acid | Primary | D4-CA | 0.05 |
| HCA | Hyocholic acid | Primary | D5-HCA | 0.05 |
| GLCA | Glycolithocholic acid | Secondary | D4-GLCA | 0.01 |
| GUDCA | Glycoursodeoxycholic acid | Secondary | D4-GUDCA | 0.02 |
| GHDCA | Glycohyodeoxycholic acid | Secondary | D4-GUDCA | 0.05 |
| GCDCA | Glycochenodeoxycholic acid | Primary | D4-GCDCA | 0.01 |
| GDCA | Glycodeoxycholic acid | Secondary | D4-GDCA | 0.05 |
| LCA-3S | Lithocholic acid 3-sulfate | Secondary | D4-LCA-3S | 0.005 |
| GCA | Glycocholic acid | Primary | D4-GCA | 0.05 |
| TLCA | Taurolithocholic acid | Secondary | D4-TLCA | 0.01 |
| TUDCA | Tauroursodeoxycholic acid | Secondary | D4-TUDCA | 0.05 |
| THDCA | Taurohyodeoxycholic acid | Secondary | D4-TUDCA | 0.05 |
| TCDCA | Taurochenodeoxycholic acid | Primary | D4-TCDCA | 0.02 |
| TDCA | Taurodeoxycholic acid | Secondary | D6-TDCA | 0.05 |
| TCA | Taurocholic acid | Primary | D4-TCA | 0.02 |
